# Multimodal neuroimaging of medial pulvinar–prefrontal circuitry in schizophrenia: a pre-registered study

**DOI:** 10.64898/2026.12.20.26371070

**Authors:** Sara Fin, Alireza Moayedikia

**Affiliations:** Department of Medical Education, Faculty of Medicine, Dentistry and Health Sciences, The University of Melbourne, Parkville, Australia; Department of Business Technology and Entrepreneurship, Swinburne University of Technology, Hawthorn, Australia

## Abstract

**Background:** Higher-order thalamic nuclei coordinate activity between cortical areas and have been implicated in schizophrenia, although findings vary. Post-mortem studies most consistently report a smaller pulvinar, including the medial pulvinar (PM), and imaging studies often find weaker thalamus–prefrontal coupling. The PM connects reciprocally with the dorsolateral prefrontal cortex (DLPFC), which is central to working-memory deficits in schizophrenia. We tested for predicted signs of PM–prefrontal dysfunction in schizophrenia, namely higher DLPFC grey-matter fractional anisotropy, weaker PM–DLPFC connectivity, lower frontal gamma power and a lower aperiodic EEG exponent (a flatter power spectrum).

**Methods:** Pre-registered predictions were tested in two independent, openly shared databases of chronic schizophrenia: multimodal MRI from the UCLA Consortium for Neuropsychiatric Phenomics (Los Angeles, USA), with bipolar disorder and attention-deficit hyperactivity disorder (ADHD) as comparison groups, and resting EEG from Semmelweis University (Budapest, Hungary). First-episode psychosis EEG from the University of Pittsburgh (USA) served as a supplementary test.

**Results:** No pre-registered prediction was supported in chronic schizophrenia or first-episode psychosis. DLPFC anisotropy tended to be lower, not higher (d = −0.30 [−0.63, +0.03]). PM–DLPFC connectivity did not differ at rest (d = −0.18 [−0.54, +0.18]) or during working memory (d = +0.06 [−0.30, +0.43]). Frontal gamma power was not significantly lower (d = −0.39 [−0.85, +0.07]), and the aperiodic exponent was not lower. Two alterations replicated across MRI scanners: lower auditory-network connectivity (d = −0.66 [−1.02, −0.30]; shared with bipolar disorder but not ADHD) and higher ventral visual grey-matter diffusivity (d = +0.61 [+0.28, +0.94]; shared with both comparison groups). Frontal EEG theta power was higher in chronic schizophrenia than in controls (d = +0.69 [+0.23, +1.16]). Adjusting for all MRI measures reduced the cognitive gap between patients with schizophrenia and controls by only 9% [−7, 25].

**Conclusions:** The predicted PM–prefrontal changes were not observed in these samples of chronic schizophrenia. The reliable differences were in sensory cortex, and lower auditory-network connectivity was shared with bipolar disorder. Larger samples, and MRI and EEG recorded in the same patients at illness onset, are needed to test for small or early PM–prefrontal changes.

## Introduction

Cognitive impairment is a hallmark of schizophrenia, alongside positive symptoms such as hallucinations and delusions and negative symptoms such as reduced motivation. Across hundreds of studies, patients score about one standard deviation below controls on most cognitive tests [1]. The deficit is of similar size in studies from different decades, regions of the world and test batteries [2]. Neuroimaging has documented brain changes that accompany the illness. Structural MRI in several thousand patients shows widespread thinner cortex, most marked in frontal and temporal regions [3], and smaller hippocampus, amygdala and thalamus [4]. Diffusion MRI shows lower white-matter fractional anisotropy (FA) across most major tracts [5]. These structural differences are widespread and mostly small to moderate. Their link to cognition is modest and not specific to the illness. In 760 patients and 957 controls, white-matter FA was related to general cognitive ability to a similar, small degree in both groups [6]. Widespread structural change is therefore unlikely to explain the size of the cognitive deficit on its own. Functional measures point to more specific circuits. Functional MRI shows altered activation of the dorsolateral prefrontal cortex (DLPFC) during working-memory and executive tasks [7,8]. EEG shows more slow-wave power at rest [9] and weaker gamma-band responses, including the 40 Hz auditory steady-state response [10,11].

Working-memory and executive deficits are among the most disabling and least treatable parts of this impairment. They are classically linked to dysfunction of the DLPFC [7,8,12,13]. Post-mortem studies implicate under-functioning parvalbumin (PV) interneurons. PV mRNA is reduced in DLPFC layers 3 and 4, and about half of PV neurons show no detectable GAD67, the main GABA-synthesising enzyme, although the number of PV cells is preserved [14,15]. Cortical gamma oscillations are associated with PV-interneuron circuits [16,17], and patients show reduced task-induced gamma and disturbed neural synchrony [10,18]. The developmental origin of these prefrontal and interneuron abnormalities remains unresolved.

The medial pulvinar (PM) is presumed to be a candidate source of these abnormalities. It is the largest pulvinar nucleus, is greatly expanded in primates, and is reciprocally connected with the DLPFC [19]. Like the mediodorsal nucleus, it is a higher-order thalamic nucleus. Such nuclei do not simply relay sensory input. They receive their driving input from the cortex and coordinate activity between cortical areas [20,21]. In macaques, the pulvinar synchronises interconnected visual areas according to attention demands, with a directed pulvinar-to-cortex influence [22]. In post-mortem studies of schizophrenia, the most consistent stereological finding in the thalamus is a smaller pulvinar, including the PM, with lower volume and fewer neurons [23–25]. Findings for the mediodorsal nucleus are mixed [25]. Because the PM is connected with the DLPFC and is smaller in schizophrenia, we hypothesised that altered PM input contributes to abnormal prefrontal development in the illness. Disrupted PM–prefrontal circuitry would then leave the DLPFC structurally immature and weakly coupled to the PM. Grey-matter anisotropy falls as dendritic arbours and intracortical myelin mature, so higher grey-matter FA indexes an immature cortex in vivo. Experimental work supports this link. In a non-human primate study, neonatal PM lesions produced an adult prefrontal cortex with higher grey-matter FA in areas 8aD, 8aV, 46 and 8C, fewer mature PV cells, reduced gamma power and impaired working memory [26]. If this mechanism operates in schizophrenia, patients should show higher DLPFC grey-matter FA and weaker PM–DLPFC coupling, particularly when the DLPFC is engaged by working memory.

Resting-state fMRI already describes a consistent thalamocortical pattern in schizophrenia: weaker coupling between the thalamus and prefrontal cortex, and stronger coupling between the thalamus and sensorimotor cortex [27,28]. The pattern is present in early and chronic illness, and its prefrontal half correlates with cognitive performance [29]. It appears in psychotic bipolar disorder in a milder form [28]. Meta-analysis of twenty seed-based experiments places the hypoconnectivity in middle-frontal, cingulate and thalamic regions and the hyperconnectivity in motor, somatosensory, temporal, occipital and insular cortex [30,31]. The two deflections are strongly negatively correlated across patients [30]. In a voxel-based study of 415 patients across five cohorts, the combination of reduced prefrontal and increased sensorimotor thalamic connectivity was the most significant functional abnormality in the illness [32]. Ketamine reproduces the sensorimotor hyperconnectivity in healthy adults [33], and cerebello-thalamo-cortical hyperconnectivity predicts conversion to psychosis [34]. These studies seed the whole thalamus or broad cortical targets. The PM–DLPFC circuit itself has rarely been isolated.

The electrophysiological markers of the PV-interneuron account divide into driven and resting measures, and they behave differently. Driven gamma deficits are well replicated: patients show reduced 40 Hz auditory steady-state responses [11,35,36]. They also show reduced mismatch negativity, with a meta-analytic effect near one standard deviation in chronic illness [37–39]. Resting spectra are less specific. The most consistent resting abnormality is an excess of slow (delta–theta) power [9,40], and band-level abnormalities overlap heavily across psychiatric disorders [41]. The exponent of the aperiodic (1/f) spectrum, which is lower when the spectrum is flatter, has been proposed as a non-invasive index of excitation–inhibition balance [42,43], but its direction in schizophrenia is unsettled. One multivariate analysis found that the exponent classified patients better than oscillatory power [44]. In chronic samples, however, the spectrum has been steeper, not flatter [45–47].

We asked whether people with schizophrenia show these signs of PM–prefrontal dysfunction, and we tested each prediction in open human data. We pre-registered four hypotheses. Compared with controls, patients with schizophrenia would show (H1) higher DLPFC grey-matter FA, (H2) weaker PM–DLPFC functional connectivity at rest and, by a pre-registered amendment, during working memory, (H1-EEG) lower frontal gamma power and (H2-EEG) a lower aperiodic EEG exponent, that is, a flatter spectrum. The answer matters either way. If the predictions hold, these measures would be non-invasive markers that link a developmental thalamic mechanism to the cognitive deficit. If they do not, the result limits how far this mechanism applies to established schizophrenia and points the search to other circuits or to earlier illness stages.

We tested the anatomical and connectivity predictions in the UCLA Consortium for Neuropsychiatric Phenomics (CNP) dataset [48,49]. The dataset combines structural, diffusion, resting-state and working-memory task MRI with extensive cognitive and clinical data in schizophrenia. It also includes bipolar disorder and attention-deficit hyperactivity disorder (ADHD), which we used as psychiatric comparison groups to ask whether any schizophrenia effect is specific to psychosis or shared with other disorders. Prior analyses of this dataset documented a generalised memory deficit in schizophrenia [50], transdiagnostic somatomotor dysconnectivity [51] and cerebello-thalamo-cortical hyperconnectivity specific to schizophrenia [34]. To our knowledge, no previous analysis of this dataset has examined PM volume, PM–DLPFC connectivity, grey-matter diffusion in the cortex, or activation during the working-memory task. MRI cannot measure the interneuron component of the hypothesis directly. We therefore tested that component, the gamma and aperiodic predictions, in a second, independent database of resting EEG in chronic schizophrenia [47,52]. Because years of illness might mask a developmental signature, we tested the same predictions in two first-episode psychosis samples [53]. In a further chronic sample, we tested gamma evoked by sounds, the form of gamma that is most reliably reduced in schizophrenia [54]. Because the hypotheses were not supported, we then asked three further questions. Does the MRI sample show the established structural alterations of schizophrenia? Is any alteration reproducible across scanners and specific to schizophrenia? How much of the cognitive deficit can MRI explain?

## Methods

### Participants

All data analysed here came from openly shared, de-identified research datasets, and none required a data use agreement. Each dataset was recorded by its original investigators; we processed and analysed the shared files. Table 1 lists, for each dataset, where and by whom it was recorded, where it is shared, its licence, the version and date we accessed it, and what we used it for. Database 1 is the UCLA Consortium for Neuropsychiatric Phenomics LA5c study, shared on OpenNeuro (ds000030) under a CC0 public-domain dedication [48,49]. Its participants were recruited in the Los Angeles area by community advertisement and clinical outreach, and all gave written informed consent under procedures approved by the Institutional Review Boards of the University of California, Los Angeles, and the Los Angeles County Department of Mental Health [48]. Database 2 was recorded at the Department of Psychiatry and Psychotherapy, Semmelweis University, Budapest, Hungary, and is shared on Zenodo under a CC BY 4.0 licence [47,52]. The first-episode psychosis samples were recorded at the University of Pittsburgh and are shared on OpenNeuro (ds003944 and ds003947) [53]. The Button-Tone dataset was recorded at the San Francisco VA Medical Center and the University of California, San Francisco, and is shared on Kaggle [54,55]. ASZED-153 was recorded at Obafemi Awolowo University, Ile-Ife, Nigeria, and is shared on Zenodo under a CC BY licence [56,57]. Each original study obtained informed consent from all participants and approval from its local ethics committee, as reported in the original publications.

**Table 1.** Datasets analysed. “Used for” gives the analyses in this study. FEP, first-episode psychosis; SCZ, schizophrenia; BP, bipolar disorder.

| Dataset | Recorded at (original investigators) | Repository, identifier and licence | Accessed | Used for |
|---|---|---|---|---|
| Database 1 (UCLA CNP LA5c) | University of California, Los Angeles, USA (Consortium for Neuropsychiatric Phenomics; Poldrack, Bilder and colleagues) [48,49] | OpenNeuro ds000030; CC0 | October 2026 | All MRI analyses; cognition and symptoms; SCZ, BP, ADHD and controls |
| Database 2 | Department of Psychiatry and Psychotherapy, Semmelweis University, Budapest, Hungary (Racz, Csukly and colleagues) [47,52] | Zenodo, doi:10.5281/zenodo.14808296; CC BY 4.0 | 4 November 2026 | Resting EEG in chronic SCZ (primary EEG test) |
| First-episode samples | University of Pittsburgh, USA (Salisbury, Seebold, Coffman and colleagues) [53] | OpenNeuro ds003944 v1.0.1 and ds003947 v1.0.1; CC0 | 4 November 2026 | Resting EEG at illness onset (supplementary test and replication) |
| Button-Tone | San Francisco VA Medical Center and University of California, San Francisco, USA (Ford, Palzes, Roach, Mathalon) [54,55] | Kaggle, broach/button-tone-sz; no licence stated | November 2026 | Tone-evoked gamma in chronic SCZ |
| ASZED-153 | Obafemi Awolowo University, Ile-Ife, Nigeria (Mosaku, Olateju, Ayodele and colleagues) [56,57] | Zenodo, doi:10.5281/zenodo.14178398; CC BY | November 2026 | Planned 40 Hz steady-state test; stopped at its pre-registered feasibility checks |

Database 1 comprised all 265 participants of OpenNeuro ds000030 with a T1-weighted scan: 125 healthy controls, 50 patients with schizophrenia (SCZ) and two psychiatric comparison groups (Table 2). The comparison groups were 49 patients with bipolar I disorder (BP; called bipolar disorder below) and 41 with ADHD. Participants were aged 21–50. Diagnoses followed the Structured Clinical Interview for DSM-IV (SCID-IV). Patients with schizophrenia were chronic and moderately ill, with a mean Brief Psychiatric Rating Scale (BPRS-24) score of 51.4, and 90% were taking antipsychotics. The dataset includes symptom ratings on the BPRS and the Scales for the Assessment of Negative and Positive Symptoms (SANS and SAPS). It also includes scores on 14 standardised cognitive tests. We computed a cognitive composite as the mean of the test scores, z-scored against controls.

**Table 2.**
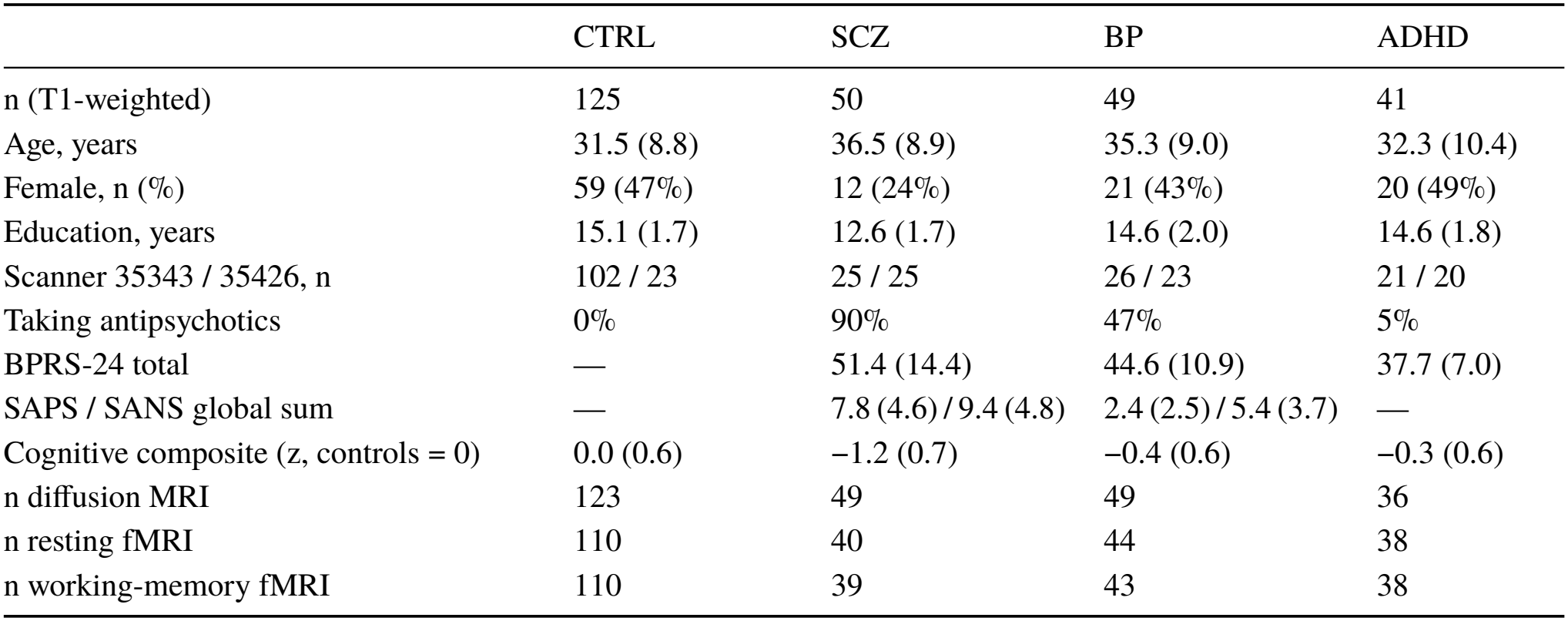
Database 1 sample characteristics. Mean (SD) unless stated; modality numbers are after quality control. CTRL, controls; SCZ, schizophrenia; BP, bipolar disorder; ADHD, attention-deficit hyperactivity disorder; BPRS, Brief Psychiatric Rating Scale; SAPS/SANS, Scales for the Assessment of Positive/Negative Symptoms.

Database 2 comprised 38 patients diagnosed using the Structured Clinical Interview for DSM-5 and 39 age- and sex-matched controls, of whom 37 in each group remained after quality control (Table 3). Patients were medicated, with illness durations of 0–28 years; chlorpromazine-equivalent doses and Positive and Negative Syndrome Scale (PANSS) ratings are provided with the data. Group assignment followed the dataset: patients were the participants with PANSS and medication records, and controls were all others. Three patients had neither an F20 nor an F25 code (one was coded as psychosis associated with encephalitis, and two had no code). They had clinical and medication records, so they were kept as patients, as in the original study. Among the analysed patients, ICD-10 diagnoses were schizophrenia (F20, n = 28), schizoaffective disorder (F25, n = 6), psychosis associated with anti-N-methyl-D-aspartate (NMDA) receptor encephalitis (n = 1) and missing codes (n = 2). Groups did not differ in age (p = 0.53) or sex (p = 1.00), and ages ranged from 18 to 65 years.

**Table 3.** Database 2 sample after quality control. Mean (SD) unless stated. IQR, interquartile range; PANSS, Positive and Negative Syndrome Scale; ICD-10 codes: F20, schizophrenia; F25, schizoaffective disorder.

|  | Patients | Controls |
|---|---|---|
| Recordings available | 38 | 39 |
| Recordings excluded (> 20% bad channels) | 1 | 2 |
| Participants analysed | 37 | 37 |
| Age, years | 34.0 (10.7) | 32.5 (9.9) |
| Male, % | 65 | 62 |
| Illness duration, years, median (range) | 5 (0–28) | — |
| Chlorpromazine equivalent dose, mg, median (IQR) | 319 (216–606) | — |
| PANSS total | 62.8 (18.4) | — |
| ICD-10 diagnosis | F20 28; F25 6; other or uncoded 3 | — |
| Clean 2-s epochs per recording | 61.8 | 60.7 |

The first-episode psychosis samples came from two public resting-state EEG datasets from the same programme [53]: OpenNeuro ds003944 (primary sample; 45 patients and 27 controls after quality control) and ds003947 (replication sample; 31 patients and 28 controls) (Table S1). Group labels, age and sex were taken from each dataset’s participants file. The dataset release provides symptom ratings (BPRS, SAPS and SANS), functioning scales, scores on the MATRICS Consensus Cognitive Battery and chlorpromazine-equivalent medication doses, but does not state the diagnostic instrument. The programme’s resting-state report describes the patients as having first-episode schizophrenia-spectrum psychosis, which at this stage includes schizophrenia, schizoaffective, schizophreniform and delusional disorder and psychosis not otherwise specified [58]. Other reports from the same programme diagnose patients using the Structured Clinical Interview for DSM-IV (SCID-IV) and require less than two months of lifetime antipsychotic exposure [59]. Participant identity was checked before analysis. In ds003944, five people had a second recording under a suffixed identifier with the same group and sex and ages days to weeks apart. Their recordings were averaged so that each person counted once. No ds003947 identifier matched ds003944. Pairs with matching age, sex and group occurred no more often than by chance, so ds003947 was treated as an independent sample.

The Button-Tone dataset [54,55] comprises 49 patients with schizophrenia or schizoaffective disorder and 32 controls (age 40.0 versus 38.4 years; 84% versus 81% male); single-trial data are available for 40 of them (15 patients, 25 controls). In ASZED-153 [56,57], the 40 Hz auditory block was recorded in 53 controls and 24 patients; the remaining patients were recorded with an earlier protocol that lacked it.

### Study design

This was a pre-registered, cross-sectional case–control study based on secondary analysis of openly shared datasets. It tested the two components of the PM–prefrontal hypothesis in patients with chronic schizophrenia and healthy controls: the circuit component with MRI (Database 1), and the interneuron component, which MRI cannot measure, with resting EEG (Database 2). In the MRI analyses, bipolar disorder and ADHD served as psychiatric comparison groups to assess specificity.

Compared with controls, patients with schizophrenia were predicted to show (H1) higher DLPFC grey-matter FA; (H2) lower PM–DLPFC functional connectivity at rest, extended by a pre-registered amendment to task-modulated coupling during working memory; (H1-EEG) lower frontal relative gamma power (30–45 Hz); and (H2-EEG) a lower frontal aperiodic exponent, that is, a flatter power spectrum. Each hypothesis was tested at a two-sided α of 0.025 and counted as supported only if the effect was significant in the predicted direction.

The two EEG hypotheses were also tested in the first-episode psychosis samples, to examine illness onset. Gamma evoked by sounds was tested in the Button-Tone and ASZED-153 samples. Analyses not specified in the pre-registrations are labelled exploratory.

Each analysis was pre-registered before its primary outcomes were computed (MRI) or before its data were downloaded (EEG). For Database 1, a dated amendment added task-modulated coupling during working memory as a secondary analysis before any connectivity, task or diffusion values had been computed.

The first-episode analysis was pre-registered on 4 November 2026, before any EEG data were downloaded. The record was then extended in four dated stages. First, operational details were fixed after seeing only the file listing. Second, after a technical test on two recordings, an amendment made bad-channel detection insensitive to blinks and excluded the mastoid electrode M2 from scalp analyses. Third, the statistical script was fixed while feature extraction was still running. Fourth, after the first statistical run, a final amendment averaged the repeat recordings of the five participants described above; results before and after this correction are reported (Table S2). The Database 2 analysis was pre-registered on the same day, before the data were downloaded, with the same hypotheses, pipeline and statistics apart from the dataset-required settings listed under preprocessing. It disclosed what was known beforehand: the dataset’s authors had reported no difference in the mean aperiodic exponent, estimated with a different method (irregular-resampling auto-spectral analysis, IRASA) on 30-s segments [47].

Before any group comparison, the retention of the three patients without an F20 or F25 code was recorded, and a strict F20 sensitivity analysis was added.

The Button-Tone analysis was pre-registered on 4 November 2026, before any file was opened. Because single trials were available for fewer than the pre-registered minimum of 30 patients, the named fallback measure became the primary measure, by an amendment made before any group comparison. For ASZED-153, a pre-registered amplitude limit and stopping rule governed whether a group comparison would be run.

All effects are reported as Cohen’s d with 95% confidence intervals. Because the databases contain different participants from different sites, they are compared only at the level of group effect sizes.

### MRI data and processing

All MRI analyses used Database 1. Its data were acquired on two Siemens 3T Trio scanners at different UCLA centres, running software versions syngo MR B15 (scanner 35343) and B17 (scanner 35426). The SCZ group was split evenly between scanners, but most controls were scanned on one of them. Scanner was therefore a covariate in every model, and every exploratory effect was checked on each scanner separately.

T1-weighted images were processed with FreeSurfer 8.2.0 (recon-all) [60]. Outputs were cortical thickness, subcortical volumes and the volumes of thalamic nuclei from FreeSurfer’s probabilistic thalamic atlas (including PM, the mediodorsal nucleus and the whole pulvinar) [61]. The cortex was divided into the 360 areas of the Glasser parcellation of the Human Connectome Project (HCP-MMP1) [62], mapped from the fsaverage template to each participant. Segmentations were checked visually in 39 randomly chosen participants and cross-validated against an independent deep-learning segmentation, SynthSeg (robust mode, as distributed with FreeSurfer 8.2.0) [63] (Table S3). Diffusion data were corrected for head motion and eddy currents with FSL eddy, with outlier replacement [64,65]. No reverse phase-encoded images were available, so susceptibility distortion was not corrected with topup. The diffusion tensor was fitted with FSL dtifit, and the b = 0 image was registered to each participant’s T1 with FreeSurfer’s boundary-based registration (bbregister) [66]. Grey-matter FA and mean diffusivity (MD) were sampled at 30%, 50% and 70% cortical depth with FreeSurfer’s mri_vol2surf and averaged within each Glasser area with mri_segstats. White-matter FA and MD were extracted from FreeSurfer white-matter regions, including the corpus callosum. The pre-registered DLPFC region of interest was the union of areas 8Ad, 8Av, 46, 9-46d and 8C, with primary motor area 4 as a control region.

Resting scans (152 volumes, repetition time 2 s) were preprocessed with fMRIPrep 24.1.1 [67]. Denoising used 24 motion parameters, 5 aCompCor components, cosine drift terms and band-pass filtering (0.01–0.1 Hz). Volumes with framewise displacement (FD) above 0.5 mm were censored, together with one volume before and two after. Participants with mean FD above 0.5 mm or less than 4 minutes of retained data were excluded, as pre-registered. Denoising and connectivity were computed with custom Python code (NumPy, SciPy and NiBabel) run inside the fMRIPrep container; nuisance regression was fitted on retained volumes, and band-pass filtering used a zero-phase Butterworth filter. Connectivity was the Fisher-z correlation between region time series in each participant’s native space. We analysed PM–DLPFC connectivity and the 360-area connectome, summarised into 12 Cole–Anticevic networks [68]. We also analysed graph measures, intrinsic timescales and connectivity gradients (diffusion-map embedding with Procrustes alignment). Directed interactions among PM, the mediodorsal nucleus and the DLPFC were estimated with spectral dynamic causal modelling (DCM) [69] in Statistical Parametric Mapping (SPM; development version from the SPM GitHub repository, October 2026) run under GNU Octave 8.4, with two small changes for Octave compatibility that are archived with the code. Group effects on DCM parameters were estimated with Parametric Empirical Bayes and Bayesian model reduction [70] and tested by label permutation.

The dataset includes a spatial working-memory capacity (SCAP) task, in which participants saw an array of 1, 3, 5 or 7 dots and, after a delay of 1.5, 3 or 4.5 s, judged whether a probe matched a dot location (48 trials, 291 volumes). Data were preprocessed with fMRIPrep using the same settings as for rest, and region time series were extracted with the resting-state regions. Each trial was modelled as encoding, maintenance and response phases, each with a mean regressor and a mean-centred load regressor. Task-modulated coupling from PM (with the mediodorsal nucleus as a comparison seed) to the DLPFC was estimated with generalised psychophysiological interaction (gPPI) analysis [71]. The task model and gPPI were implemented in custom Python code (NumPy, SciPy and statsmodels), with the SPM canonical double-gamma haemodynamic response function; interaction terms were formed from the seed blood-oxygen-level-dependent (BOLD) signal without deconvolution. Inclusion criteria were the same as for rest.

### EEG data and preprocessing

Database 2 contains eyes-closed resting EEG (110–304 s, median 121 s) recorded with a 64-channel Neuroscan system at 1000 Hz with a linked-mastoid reference, together with vertical and horizontal electrooculogram (EOG) and electrocardiogram (ECG) channels; the mains frequency at the recording site is 50 Hz. We downloaded the raw recordings and the clinical table on 4 November 2026 and verified both against the repository checksums. The first-episode datasets contain about 5 minutes of eyes-open resting EEG (central fixation) recorded with a 60-channel 10-10 cap on an Elekta Neuromag Vectorview system, with vertical EOG and ECG; ds003944 was sampled at 1000 Hz and ds003947 mostly at 3000 Hz, with a slightly different set of temporal electrodes. The Button-Tone dataset contains 64-channel EEG sampled at 1024 Hz in three conditions: participants pressed a button that delivered a tone, heard the same tones without pressing, or pressed without a tone. Its release provides averaged event-related potentials (ERPs; −1.5 to +1.5 s, nine fronto-central electrodes) for all participants.

Resting EEG (Database 2 and the first-episode samples) was processed by the same script with no manual artefact selection. Channel names and types were read from each recording, EOG and ECG channels were identified by name, and standard 10-05 electrode positions were attached. Mastoid electrodes (M1, M2) and the cerebellar sites CB1 and CB2, which have no standard 10-05 position, were set aside as non-scalp channels, leaving 60 scalp electrodes. Data were band-pass filtered at 1–100 Hz with a zero-phase FIR filter, with a notch at the mains frequency and its harmonics (50 Hz in Database 2; 60 Hz in the first-episode samples). For bad-channel detection, EOG and ECG were first regressed out of a detection-only copy of the data, so that blinks would not mark prefrontal channels as bad. A channel was then marked as bad if it was flat (SD < 0.5 µV) or its log standard deviation had a robust z-score (median and MAD) above 3.5. Bad channels were interpolated with spherical splines [72], and a recording with more than 20% bad channels was excluded. Data were re-referenced to the average of the 60 scalp electrodes. Independent component analysis (ICA; FastICA) [73] was fitted to a 250 Hz copy of the data, with up to 30 components and a fixed random seed. Components correlated with the EOG or ECG channel were removed from the full-rate data (median 1 per recording in Database 2). The data were cut into non-overlapping 2-s epochs, and an epoch was rejected if any scalp channel exceeded 150 µV peak to peak. Database 2 recordings lasted about 2 minutes, so a recording was excluded if fewer than 30 clean epochs remained. For the 5-minute first-episode recordings, the minimum was 60 clean epochs. Power spectra were estimated with Welch’s method, with one 2-s Hann window per epoch (0.5 Hz resolution), averaged over epochs.

### EEG analysis

Measures were computed for a frontal region (all Fp, AF and F electrodes, excluding FC and FT; 14 electrodes in Database 2) and for the whole scalp. The frontal region was primary for both hypotheses. Relative band power is power in a band divided by total power from 1 to 45 Hz, computed per channel and averaged over the region, for delta (1–4 Hz), theta (4–8 Hz), alpha (8–13 Hz), beta (13–30 Hz) and gamma (30–45 Hz, below the line-noise frequency). The region-mean spectrum was parameterised with the FOOOF (fitting oscillations and one over f) algorithm [43] in fixed mode between 2 and 40 Hz, with peak width 1–8 Hz, at most 6 peaks and minimum peak height 0.1. The aperiodic exponent is the slope of the 1/f background, and a lower value means a flatter spectrum [42]. Individual alpha peak frequency is the centre frequency of the largest FOOOF peak between 7 and 14 Hz. Aperiodic-adjusted gamma is the mean of log power minus the aperiodic fit over 30–45 Hz, which separates oscillatory gamma from a change in the background slope. A muscle index, log power from 70 to 98 Hz at temporal electrodes, served as a covariate for muscle contamination of gamma. Fits with R^2^ below 0.90 were flagged.

For the Button-Tone dataset, the pre-registered primary measure was single-trial phase-locking of the early auditory gamma response, measured as pairwise phase consistency (PPC) [74], with evoked gamma power from the averaged response named as the fallback. Evoked gamma was the 6-cycle Morlet power at 30–50 Hz of each participant’s averaged ERP to passively heard tones, averaged over Fz, FCz, Cz, FC3, FC4, C3 and C4. The outcome was log_10_ of power at 20–100 ms divided by power at −150 to −50 ms. A group-blind check confirmed that the response was present in 94% of participants (t = 10.25). N1 suppression, the data-integrity check, used the mean amplitude at 80–100 ms over Fz, FCz and Cz. The button-press-only response was subtracted from the button-press–tone response and compared with the tone-only response. For ASZED-153, the 40 Hz block consisted of two 2-s tone blocks per session, with about three sessions per participant.

### Statistical analysis

Group effects were estimated with ordinary least squares and heteroskedasticity-consistent (HC3) robust standard errors [75], adjusted for age and sex and, for Database 1, also for scanner and (in fMRI analyses) mean FD. Effect sizes are Cohen’s d computed from the adjusted t as d = t·√(1/n_1_ + 1/n_0_). For Database 1, 95% confidence intervals were d ± 1.96·√(1/n_1_ + 1/n_0_); for the EEG samples they were (t ± t_0.975_)·√(1/n_1_ + 1/n_0_), which differs by at most 0.01. Correlations use Fisher-z intervals, proportions use Wilson intervals, and variance explained and mediated effects use bootstrap intervals. For each primary hypothesis we also report Freedman–Lane permutation p values [76,77] (5,000 permutations for the EEG samples). Secondary and exploratory families were corrected by false discovery rate (FDR) [78].

For Database 1, whole-network effects were tested with the network-based statistic [79], implemented in Python with NetworkX [80] for connected components (edge threshold |t| > 3.0; family-wise error from 1,000 label permutations). An exploratory finding was called robust only if it survived FDR, had the same sign and |d| ≥ 0.3 on both scanners, survived restriction to low motion (FD < 0.2 mm) and exclusion of scans with ghosting artefacts, and survived adjustment for the global mean of the measure. Agreement with the meta-analyses of the Enhancing NeuroImaging Genetics through Meta-Analysis (ENIGMA) consortium used the ENIGMA Toolbox [81]. Individual deviations in cortical thickness were expressed relative to the controls of Database 1: in each of the 68 regions of the Desikan–Killiany atlas, an extreme deviation was defined as thickness below the controls’ 2.5th percentile.

For Database 2, ten secondary outcomes were corrected by FDR: whole-scalp gamma and exponent, plus frontal and whole-scalp alpha peak, theta, alpha and adjusted gamma. Sensitivity analyses for the primary tests used participants with at least 45 clean epochs only, added recording covariates (clean epochs, bad channels, ICA components), added the muscle index (gamma), and excluded fits with R^2^ below 0.90 (exponent). They also restricted the sample to the 61 participants included in the original study and to the strict F20 subsample, and used the authors’ own 30-s segments, cleaned with the multiple artifact rejection algorithm (MARA), as an alternative preprocessing. Exploratory analyses, not pre-registered, were Spearman correlations of the primary outcomes with illness duration, chlorpromazine-equivalent dose and PANSS total; distribution checks (group medians, rank tests and log transformation), added after the primary results were seen; the association of age with the aperiodic exponent as a plausibility check; and a DerSimonian–Laird random-effects meta-analysis [82] of the three EEG samples with a first-episode versus chronic contrast. The first-episode and Button-Tone samples were analysed with the same statistics as Database 2.

To verify the main MRI results, they were recomputed from the raw tables with separately written code, without reference to the original analysis scripts; all effect sizes were reproduced, and one permutation p value was corrected as a result. Primary EEG results were recomputed with an independent implementation (NumPy, hand-coded HC3) and with Mann–Whitney tests.

### Software

All processing and analysis were scripted, with no manual artefact selection or manual editing of segmentations, and every participant within a dataset was processed by the same code. Table S4 lists the software for each step. Established packages were used for image processing, EEG preprocessing and spectral parameterisation; steps without a standard implementation (connectivity extraction, the SCAP task model and gPPI, the network-based statistic, permutation and bootstrap procedures, the intraclass correlation coefficient (ICC) and the normative deviations) were implemented in custom Python code. Two small changes were made to SPM for compatibility with GNU Octave; they do not alter the model and are archived with the code.

## Results

### MRI did not show the predicted PM–prefrontal signature in schizophrenia

None of the pre-registered MRI predictions was supported (Fig. 1A; Table 4). DLPFC grey-matter FA was lower, not higher, in patients with schizophrenia (0.172 versus 0.182 in controls; d = −0.30 [−0.63, +0.03]). This confidence interval excludes all but a negligible increase. The primary-motor control region did not differ (d = −0.07 [−0.40, +0.26]). PM–DLPFC connectivity at rest did not differ between groups (d = −0.18 [−0.54, +0.18]; Freedman–Lane p = 0.28). The same held for the whole pulvinar, for the mediodorsal nucleus (d = −0.08) and for each DLPFC area separately. During the working-memory task, task-modulated PM→DLPFC coupling did not differ (coupling × load d = +0.06 [−0.30, +0.43]). PM volume did not differ (d = +0.02 [−0.31, +0.35]). Spectral DCM showed no change in directed PM→DLPFC influence in either hemisphere, and PM–DLPFC connectivity did not mediate the working-memory deficit (indirect effect −0.007 [−0.04, +0.03]). Table 4 lists every pre-registered and related test with its verdict. The only nominally significant entry, a trend toward stronger DLPFC→PM influence in the left hemisphere, was not significant when its p value was calibrated by permutation. DLPFC grey-matter MD, by contrast, was higher in patients with schizophrenia (d = +0.36 [+0.03, +0.69], uncorrected). Lower FA together with higher MD is more consistent with lower tissue density than with immaturity, although the MD difference was uncorrected and the FA difference was not significant.

**Fig. 1.**
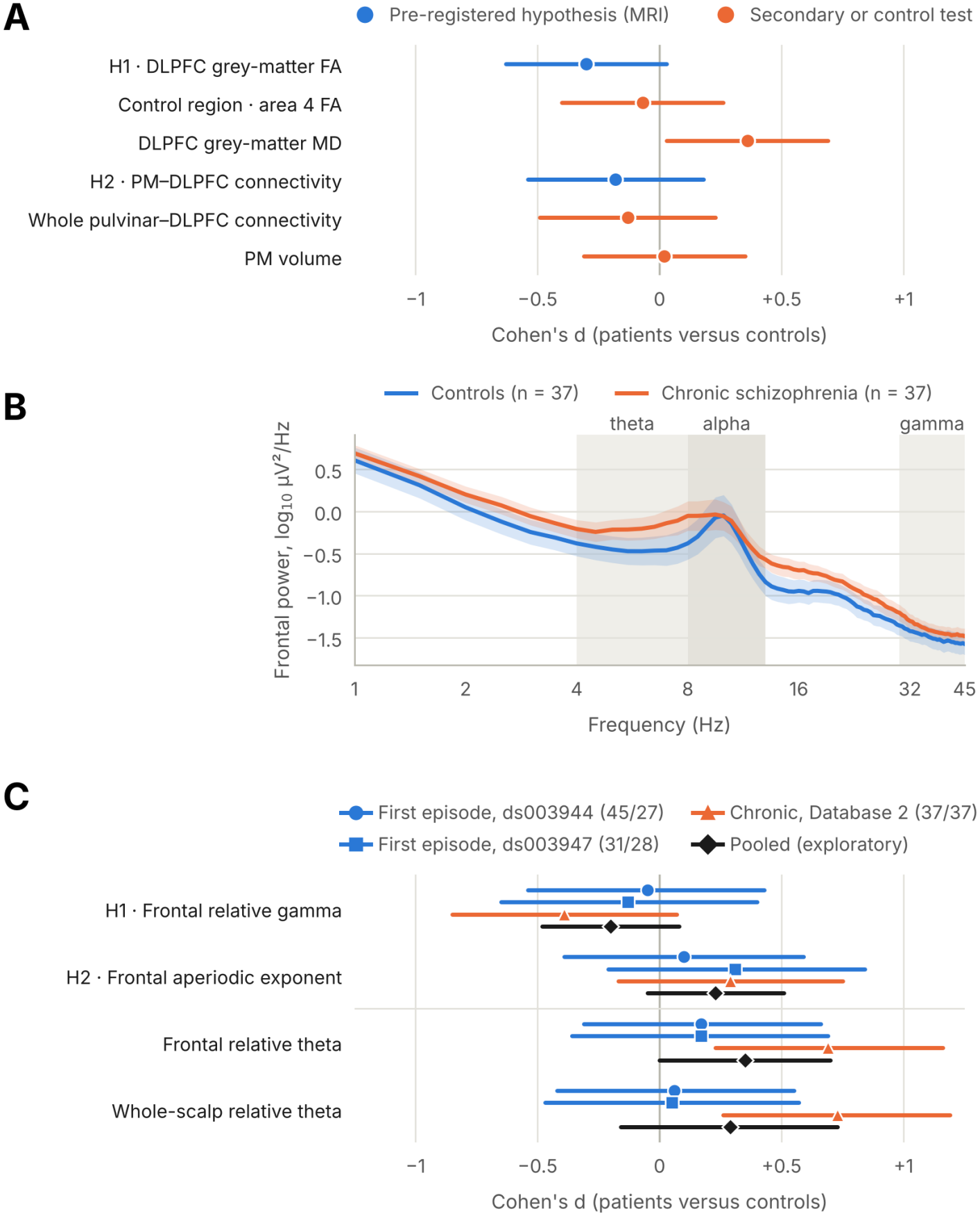
Pre-registered tests of the PM–prefrontal hypothesis with MRI and resting EEG. Each point is the difference between patients and controls expressed as Cohen’s d, and each horizontal line is its 95% confidence interval; an interval that includes zero indicates no difference at the uncorrected 5% level. **A**, MRI tests in schizophrenia (Database 1). Effects are for patients with schizophrenia versus healthy controls, adjusted for age, sex and scanner (and head motion for connectivity); positive values mean higher in patients. Blue points are the two pre-registered hypotheses, stated before the data were analysed: H1 predicted higher DLPFC grey-matter FA (d > 0), and H2 predicted weaker PM–DLPFC resting-state connectivity (d < 0). Orange points are secondary and control tests that help to interpret them: FA in a control region (primary motor area 4), DLPFC grey-matter mean diffusivity (MD), connectivity between the whole pulvinar and the DLPFC, and PM volume. Sample sizes are given in Table 2. **B**, Average frontal power spectrum in Database 2 (eyes-closed rest) for controls (blue, n = 37) and patients with chronic schizophrenia (orange, n = 37). Power is shown on a logarithmic scale against frequency; shading is the 95% confidence interval of the group mean, and grey bands mark the theta (4–8 Hz), alpha (8–13 Hz) and gamma (30–45 Hz) ranges. **C**, Group differences in the three resting EEG samples. Rows show the two pre-registered outcomes, frontal relative gamma power (H1-EEG, labelled H1 in the panel) and the frontal aperiodic exponent (H2-EEG, labelled H2), for which the hypotheses predicted lower values in patients, and the secondary theta outcomes. Blue circles and blue squares, the two first-episode psychosis samples (ds003944, 45 patients and 27 controls; ds003947, 31 patients and 28 controls; eyes open); orange triangles, chronic schizophrenia in Database 2 (37 and 37; eyes closed); black diamonds, random-effects pooled estimate (exploratory). Effects are adjusted for age and sex.

**Table 4.** Pre-registered and related tests in schizophrenia. Cohen’s d [95% CI] versus controls. DLPFC, dorsolateral prefrontal cortex; FA, fractional anisotropy; MD, mean diffusivity; PM, medial pulvinar; DCM, dynamic causal modelling; SCAP, spatial working-memory capacity task; gPPI, generalised psychophysiological interaction.

| Test | d [95% CI] | p | Verdict |
|---|---|---|---|
| H1: DLPFC grey-matter FA | −0.30 [−0.63, +0.03] | 0.075 | Not supported (opposite sign) |
| Control region: area 4 FA | −0.07 [−0.40, +0.26] | n.s. | — |
| DLPFC grey-matter MD | +0.36 [+0.03, +0.69] | 0.036 (uncorrected) | Higher (uncorrected) |
| H2: PM–DLPFC connectivity, rest | −0.18 [−0.54, +0.18] | 0.33 (Freedman–Lane 0.28) | Not supported |
| Whole pulvinar–DLPFC connectivity | −0.13 [−0.49, +0.23] | n.s. | — |
| PM volume | +0.02 [−0.31, +0.35] | n.s. | Null |
| DCM PM→DLPFC, left / right | −0.09 [−0.45, +0.27] / −0.01 [−0.37, +0.35] | n.s. | Null |
| DCM DLPFC→PM, left | +0.23 [−0.13, +0.59] | permutation ≈ 0.10 | Not significant after calibration |
| Mediation via PM–DLPFC (composite) | indirect −0.007 [−0.04, +0.03] | — | Null |
| PM→DLPFC coupling × load (SCAP gPPI) | +0.06 [−0.30, +0.43] | 0.74 | Not supported |
| DLPFC maintenance × load (SCAP) | −0.10 [−0.47, +0.27] | 0.59 | Null |

### Resting EEG in chronic schizophrenia did not show reduced gamma power or a flatter aperiodic spectrum, but theta power was increased

In Database 2, 74 of 77 recordings passed quality control. Three were excluded for more than 20% bad channels (one patient, two controls; Table 3). Every recording had EOG and ECG channels. The median recording kept 59 clean 2-s epochs, and all aperiodic fits had R^2^ ≥ 0.90. Data quality did not differ between groups (clean epochs d = +0.06, bad channels d = −0.27, ICA components d = +0.34, fit R^2^ d = +0.08, muscle index d = −0.04; all p ≥ 0.15).

Neither pre-registered EEG prediction was supported (Fig. 1B,C; Table 5). Frontal relative gamma power was 0.044 (SD 0.026) in patients and 0.056 (0.042) in controls (d = −0.39 [−0.85, +0.07], p = 0.10; permutation p = 0.09). The mean difference depended on a few participants. Group medians were the same (0.034 and 0.035), and the difference came from five controls with relative gamma of 0.12–0.13. Rank-based (p = 0.63) and log-transformed analyses (d = −0.20) showed no effect, and the difference was absent (d = 0.00) in the segments cleaned by the dataset’s authors (Tables S5 and S6). The frontal aperiodic exponent was 1.27 (0.29) in patients and 1.19 (0.33) in controls (d = +0.29 [−0.17, +0.75], p = 0.22; permutation p = 0.21). The spectrum therefore tended to be steeper in patients, the opposite of the prediction. Both results held in every sensitivity analysis, including the original study’s 61 participants, the strict F20 subsample and the authors’ alternative preprocessing (Table S5). Across analyses, d ranged from −0.45 to 0.00 for gamma and from +0.29 to +0.42 for the exponent. Our pipeline and the authors’ agreed closely (r = 0.77 for gamma and 0.66 for the exponent, n = 59). An independent re-implementation reproduced both estimates exactly. Within patients, neither outcome was related to illness duration, medication dose or symptom severity (all |ρ| ≤ 0.12).

**Table 5.** Database 2 EEG results. Cohen’s d [95% CI], patients versus controls, adjusted for age and sex; p uncorrected, q FDR-corrected; sample sizes are patients / controls.

| Outcome | Database 2, chronic (37 / 37) | p or q | Three EEG samples pooled, ex-ploratory (113 / 92) |
|---|---|---|---|
| H1-EEG: frontal relative gamma | −0.39 [−0.85, +0.07] | p = 0.10 | −0.20 [−0.48, +0.08] |
| H2-EEG: frontal aperiodic exponent | +0.29 [−0.17, +0.75] | p = 0.22 | +0.23 [−0.05, +0.51] |
| Frontal relative theta | +0.69 [+0.23, +1.16] | q = 0.019 | +0.35 [+0.00, +0.70] |
| Whole-scalp relative theta | +0.73 [+0.26, +1.19] | q = 0.019 | +0.29 [−0.16, +0.73] |
| Whole-scalp relative gamma | −0.35 [−0.81, +0.11] | q = 0.32 | — |
| Whole-scalp aperiodic exponent | +0.25 [−0.22, +0.71] | q = 0.37 | — |
| Frontal gamma above the aperiodic fit | −0.31 [−0.77, +0.16] | q = 0.32 | — |
| Frontal alpha peak frequency | −0.39 [−0.87, +0.08] | q = 0.32 | — |
| Whole-scalp relative alpha | −0.28 [−0.75, +0.18] | q = 0.32 | — |

Relative theta power was higher in patients, both frontally (d = +0.69 [+0.23, +1.16]) and over the whole scalp (d = +0.73 [+0.26, +1.19]; both q = 0.019). The increase remained after log transformation, in rank tests (p ≤ 0.012) and in the strict F20 subsample (d = +0.70 and +0.71). The group spectra show the same pattern: more power from 1 to 8 Hz and a smaller alpha peak in patients (Fig. 1B). No other secondary outcome survived correction (all q ≥ 0.32; Tables 5 and S7). Two plausibility checks were met: the aperiodic exponent declined with age (r = −0.25, p = 0.03), and the median alpha peak was 10.05 Hz.

### Resting EEG at the first episode of psychosis did not show reduced gamma power or a flatter aperiodic spectrum

The same pre-registered hypotheses were tested in two public first-episode psychosis datasets from one programme [53]: a primary sample (ds003944; 45 patients, 27 controls after quality control) and a replication sample (ds003947; 31 patients, 28 controls). The pipeline was the same as for Database 2 (Methods). The two samples were similar in age, sex and recording quality, and groups did not differ in age or sex in either (Table S1).

Across the two samples, 135 of 143 recordings passed quality control, and every exclusion was for fewer than 60 clean epochs. In the primary sample, data quality did not differ between groups (all p ≥ 0.09). Frontal relative gamma was 0.065 (SD 0.038) in patients and 0.066 (0.050) in controls (d = −0.05 [−0.54, +0.43], p = 0.83). The aperiodic exponent was 1.13 (0.33) versus 1.10 (0.40) (d = +0.10 [−0.39, +0.59], p = 0.68), again in the direction of a steeper spectrum (Fig. 1C; Fig. S1A,C; Table S8). Both results held in every sensitivity analysis (Table S2), and rank-based tests agreed (Mann–Whitney p ≥ 0.19). Before the participant-identity correction, the estimates were almost identical (d = −0.07 and +0.12). None of the ten secondary outcomes survived FDR correction (all q ≥ 0.56; Tables S8 and S9). The largest was lower whole-scalp relative alpha in patients (d = −0.38 [−0.86, +0.11]).

In the replication sample, frontal gamma did not differ (d = −0.13 [−0.65, +0.40], p = 0.63). The exponent again tended to be higher in patients (d = +0.31 [−0.21, +0.84], p = 0.24; Fig. S1B,C). Pooled across 76 first-episode patients and 55 controls, frontal gamma was d = −0.10 [−0.46, +0.25], which excludes a moderate reduction. The exponent was d = +0.23 [−0.12, +0.58], which excludes more than a small flattening. As plausibility checks, the exponent declined with age in both samples (r = −0.22 and −0.35), as expected from the ageing literature [83], and the median alpha peak was 10.1 Hz.

Fifteen recordings (11%) had poor aperiodic fits. Their spectra levelled off into a raised floor above about 20 Hz, consistent with muscle or amplifier noise that a fixed 1/f model cannot capture (Fig. S2). When the six poor fits in the primary sample were excluded, the exponent difference remained non-significant (d = −0.22 [−0.74, +0.30]; Table S2).

Pooled across the three resting EEG samples (113 patients, 92 controls; random effects), frontal gamma was d = −0.20 [−0.48, +0.08] and the aperiodic exponent d = +0.23 [−0.05, +0.51] (Fig. 1C). Estimates were consistent across samples (heterogeneity p ≥ 0.57) and did not differ between first-episode and chronic illness (p ≥ 0.30). Theta, by contrast, was higher in chronic patients but not at the first episode (whole-scalp stage contrast p = 0.025). This contrast is confounded by medication and by the recording condition, which was eyes closed in Database 2 and eyes open at the first episode.

### Tone-evoked gamma power was lower in chronic schizophrenia but did not differ significantly from controls

Because the gamma deficit of schizophrenia is best established for driven activity, we pre-registered a test of gamma evoked by passively heard tones in the openly shared Button-Tone dataset [54]: 49 patients with schizophrenia or schizoaffective disorder and 32 controls. The pre-registered primary measure, single-trial phase-locking [74], was available for fewer than the pre-registered minimum of 30 patients. Evoked gamma power in the averaged response, the named fallback, therefore became the primary measure (Methods). The data-integrity check replicated the published N1-suppression deficit (d = −0.61 [−1.06, −0.16], p = 0.009). Evoked gamma did not differ significantly between groups (d = −0.41 [−0.86, +0.05], p = 0.077; permutation p = 0.071). By the pre-registered criteria the test was inconclusive. Two exploratory variants were nominally significant: a Cz-only version (Table S10) and a rank-based test (Mann–Whitney p = 0.023). Phase-locking in the 40-participant single-trial subset did not differ (d = −0.09 [−0.75, +0.57]). Patients also had a smaller auditory N1 to tones (d = +0.58 [+0.13, +1.03]; the N1 is negative, so a positive d means a smaller response), and evoked gamma correlated with N1 amplitude (Spearman ρ = −0.29). Adjusted for N1, the group difference was d = −0.29 [−0.75, +0.16], so part of the gamma difference is shared with the N1 reduction. We also pre-registered a test of the 40 Hz auditory steady-state response in the ASZED-153 dataset [56,57] with group-blind feasibility gates. The response was present (median 40 Hz signal-to-noise ratio 1.67 during tones versus 1.07 in silence; p = 5 × 10^−5^). However, 20 of the 24 patients with the task exceeded the pre-registered amplitude limit, leaving four usable patients. Under the pre-registered stopping rule, no group comparison was run.

### The predicted circuit-level changes were not supported in any of the databases

The samples gave the same answer (Fig. 2A). Different participants and sites contribute to each row of the figure, so the comparison is at group level only. Each effect is signed so that a positive value is the predicted change. Neither circuit prediction held in Database 1: prefrontal FA differed in the opposite direction (signed d = −0.30), and PM–DLPFC connectivity did not differ at rest (+0.18) or during working memory (−0.06). The same was true of the electrophysiological predictions in Database 2: gamma was not reliably lower (signed +0.39, driven by a few controls, with equal medians), and the aperiodic exponent differed in the opposite direction (−0.29). The first-episode samples agreed (pooled +0.10 and −0.23). Gamma evoked by tones was in the predicted direction but not significant (signed +0.41 [−0.05, +0.86]; p = 0.077), and part of the difference was shared with the smaller N1. The only predicted feature present was the working-memory deficit (+0.78), which is expected in schizophrenia under most accounts. Across two independent databases at the same illness stage and two measurement modalities, with a supplementary test at illness onset, no circuit-level prediction was supported.

**Fig. 2.**
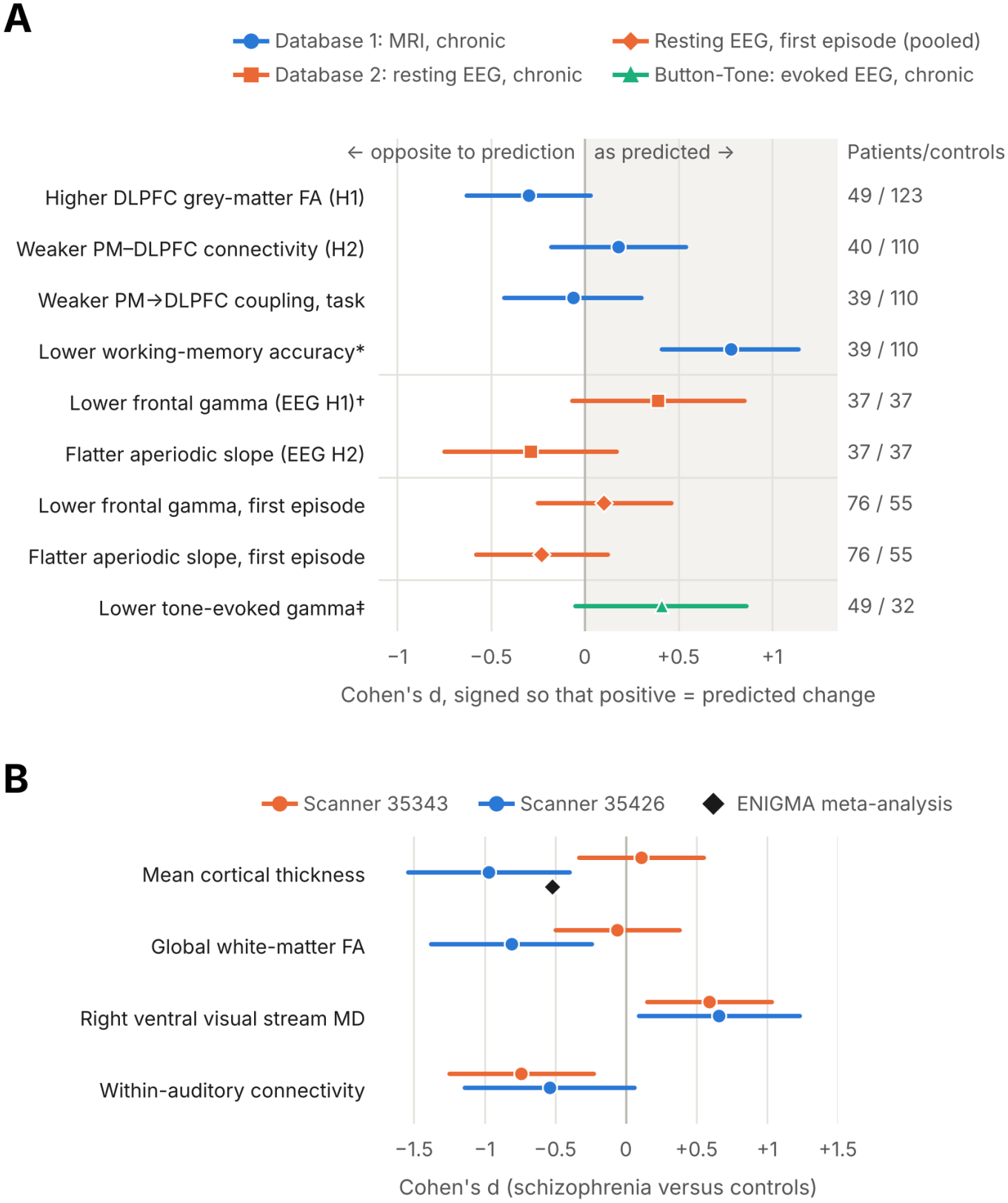
Summary of the pre-registered predictions across the databases, and scanner dependence of the structural effects in Database 1. **A**, Each row is one prediction of the PM–prefrontal hypothesis, and effects are signed so that a positive value is the predicted change (for example, higher FA or lower gamma in patients); the shaded area marks the predicted direction. Points are Cohen’s d (patients versus controls) and horizontal lines are 95% confidence intervals. Sample sizes (patients/controls) are shown at right. Colours show the method and symbols the sample: blue circles, MRI in Database 1; orange squares, resting EEG in Database 2 (chronic schizophrenia); orange diamonds, resting EEG in the two first-episode psychosis samples, pooled; green triangles, tone-evoked EEG gamma in the Button-Tone sample. EEG H1 and EEG H2 in the panel are H1-EEG and H2-EEG. *Expected in schizophrenia under most accounts and not specific to the PM–prefrontal hypothesis. †The mean difference was driven by a few controls; group medians were equal (rank test p = 0.63). ‡Partly shared with the smaller N1 response in patients (adjusted d = −0.29). The samples contain different participants from different sites, so comparisons across rows are at group level only. **B**, Scanner dependence in Database 1. Each row compares patients with schizophrenia with controls separately on each scanner. Orange, scanner 35343 (software syngo MR B15); blue, scanner 35426 (syngo MR B17); black diamond, the effect on mean cortical thickness reported by the ENIGMA schizophrenia meta-analysis, shown for reference. Cortical thinning and lower white-matter FA appeared only on scanner 35426, whereas higher right ventral visual stream MD and lower within-auditory connectivity had the same direction on both scanners.

### The established structural effects of schizophrenia depended on the MRI scanner

The exploratory analyses of Database 1 asked where patients with schizophrenia differed from controls, and whether these differences were specific to schizophrenia. Across the whole sample, the schizophrenia pattern of regional cortical thinning resembled the ENIGMA meta-analytic map (r = 0.33 [0.10, 0.53]; spatial permutation p = 0.06). Its magnitude, however, was about a third of the published size (mean thickness d = −0.19 [−0.52, +0.14] versus −0.52) [3]. The effects for hippocampus, thalamus and lateral ventricles were all significantly smaller than published [4]. The attenuation reflected a scanner × group interaction (p = 0.009; Fig. 2B). On scanner 35426, patients with schizophrenia showed thinning of meta-analytic size or larger (d = −0.97 [−1.54, −0.40]) and lower white-matter FA (d = −0.81 [−1.38, −0.24]). Patients with bipolar disorder scanned there also showed thinning (d = −0.93). On scanner 35343 these effects were absent, whereas the sensory findings described below had the same sign on both scanners. The difference was not explained by image artefacts, motion, demographics, symptom severity or medication. Because the scanner dependence could reflect a segmentation failure on one scanner, we repeated the subcortical and cortical volumetry with an independent deep-learning segmentation, SynthSeg. The two methods agreed closely (ICC of 0.92 or higher for every structure except the nucleus accumbens, 0.84; Table S3) and gave near-identical schizophrenia effects (Fig. S3). These included the scanner-specific cortical reduction and larger pallidum (d = +0.50 [+0.18, +0.83]) and putamen volumes in schizophrenia. The larger volumes were associated with antipsychotic use. The scanner dependence was therefore a property of the images, not of the segmentation.

### The reproducible alterations in schizophrenia were located in sensory cortex

Three exploratory findings met every pre-specified robustness criterion (Methods). Table S11 lists each exploratory finding against these criteria, together with the findings that failed them. Two of the three robust findings concerned sensory cortex.

In schizophrenia, connectivity within the auditory network was lower (d = −0.66 [−1.02, −0.30]; Fig. 3A). The comparison groups showed that this difference extended to bipolar disorder but not to ADHD. The bipolar group showed lower auditory–language (d = −0.76 [−1.11, −0.41]), auditory–default and auditory–multimodal connectivity (Fig. 3A), and the schizophrenia and bipolar groups did not differ from each other on any auditory measure (|d| ≤ 0.33). A combined auditory composite was lower in the two groups together (d = −0.60 [−0.88, −0.32]), with the same direction on both scanners. It was not explained by medication and was unrelated to hallucination severity. Across all 78 network pairs, the only FDR-significant block in schizophrenia was within-auditory connectivity. Four of the six significant blocks in bipolar disorder involved the auditory network (Fig. 3B). ADHD showed no significant block.

**Fig. 3.**
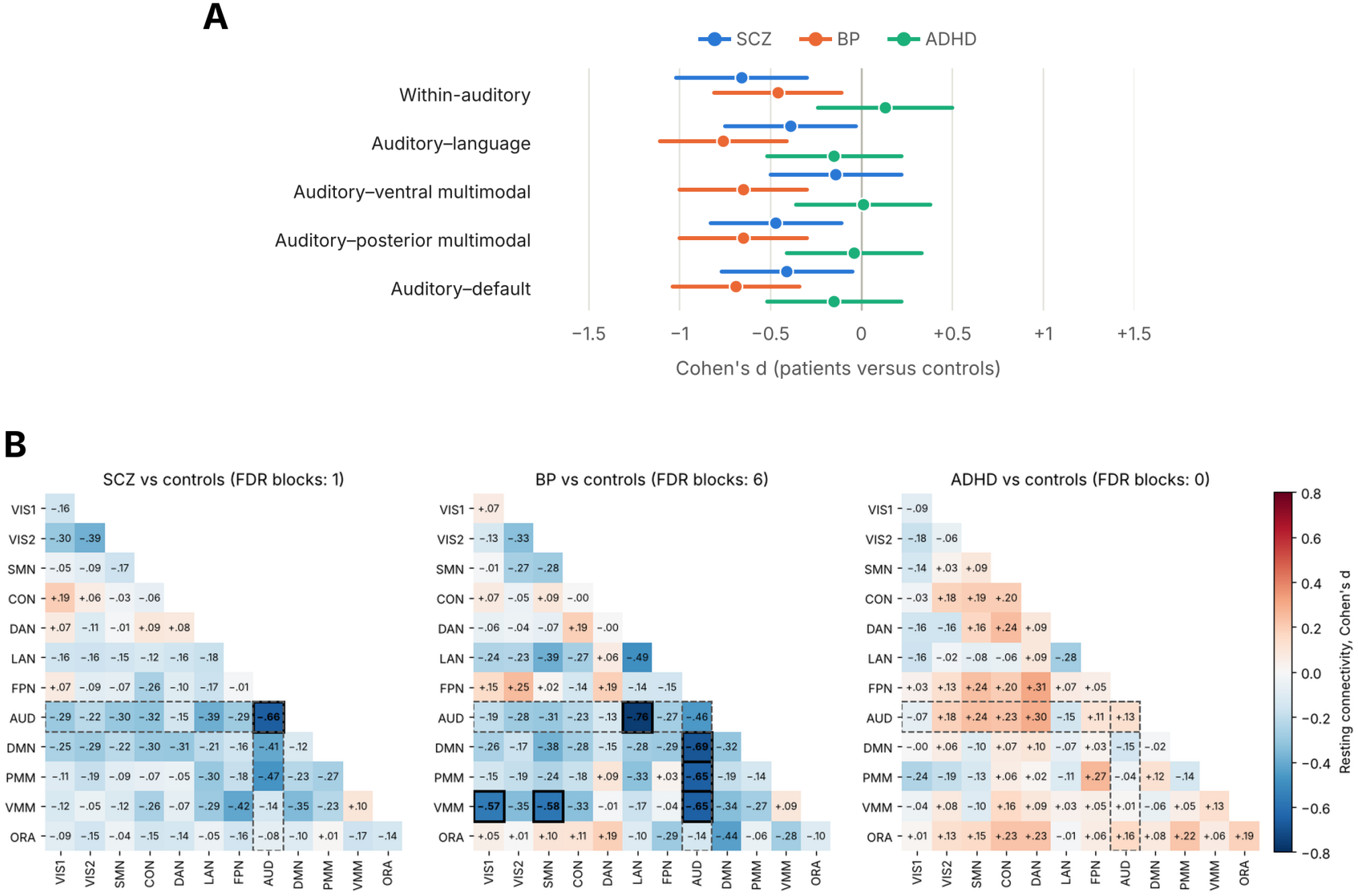
Auditory-network connectivity is reduced in schizophrenia and bipolar disorder but not in ADHD (Database 1). **A**, Resting-state connectivity of the auditory network: connectivity within the auditory network and between it and the language, ventral multimodal, posterior multimodal and default networks. Points are Cohen’s d (patients versus controls) and horizontal lines are 95% confidence intervals. Blue, schizophrenia (SCZ); orange, bipolar disorder (BP); green, ADHD; each group is compared with the same controls. **B**, Whole-brain resting-state connectivity between and within the 12 Cole–Anticevic networks, compared with controls for schizophrenia (left), bipolar disorder (centre) and ADHD (right). Each cell shows Cohen’s d for the mean connectivity of one network pair (the diagonal is connectivity within a network); blue means lower and red higher connectivity in patients. The dashed row and column mark the auditory network (AUD), and black boxes mark blocks that survived false discovery rate correction (q < 0.05); the number of such blocks is given above each panel. VIS1, VIS2, primary and secondary visual; SMN, somatomotor; CON, cingulo-opercular; DAN, dorsal attention; LAN, language; FPN, frontoparietal; DMN, default mode; PMM, posterior multimodal; VMM, ventral multimodal; ORA, orbito-affective.

Grey-matter diffusivity was higher in schizophrenia, mainly in right ventral occipito-temporal cortex, without cortical thinning. Eight areas were FDR-significant: seven in the right hemisphere (PIT, FFC, LO2, V8, PH, TE2p and TGv) and left pOFC. A composite of the nine right ventral visual stream areas that were FDR-significant for MD or FA (these seven areas plus TE2a and VVC, which were significant for FA) gave d = +0.61 [+0.28, +0.94], with d = +0.59 and +0.66 on the two scanners. The effect survived every robustness check, but the comparison groups showed that it was not specific to schizophrenia (Fig. 4A). Mapped across the whole cortex, the increases in MD concentrated in ventral occipito-temporal cortex in all three patient groups (Fig. 4B). BP (d = +0.38 [+0.05, +0.71]) and ADHD (d = +0.70 [+0.33, +1.07]) showed similar increases, and the three patient groups did not differ from one another (p = 0.49). Whole-cortex MD was also higher in BP and ADHD (both d = +0.47). Because the ventral areas were selected from the SCZ contrast, the BP and ADHD estimates for the composite are slightly inflated.

**Fig. 4.**
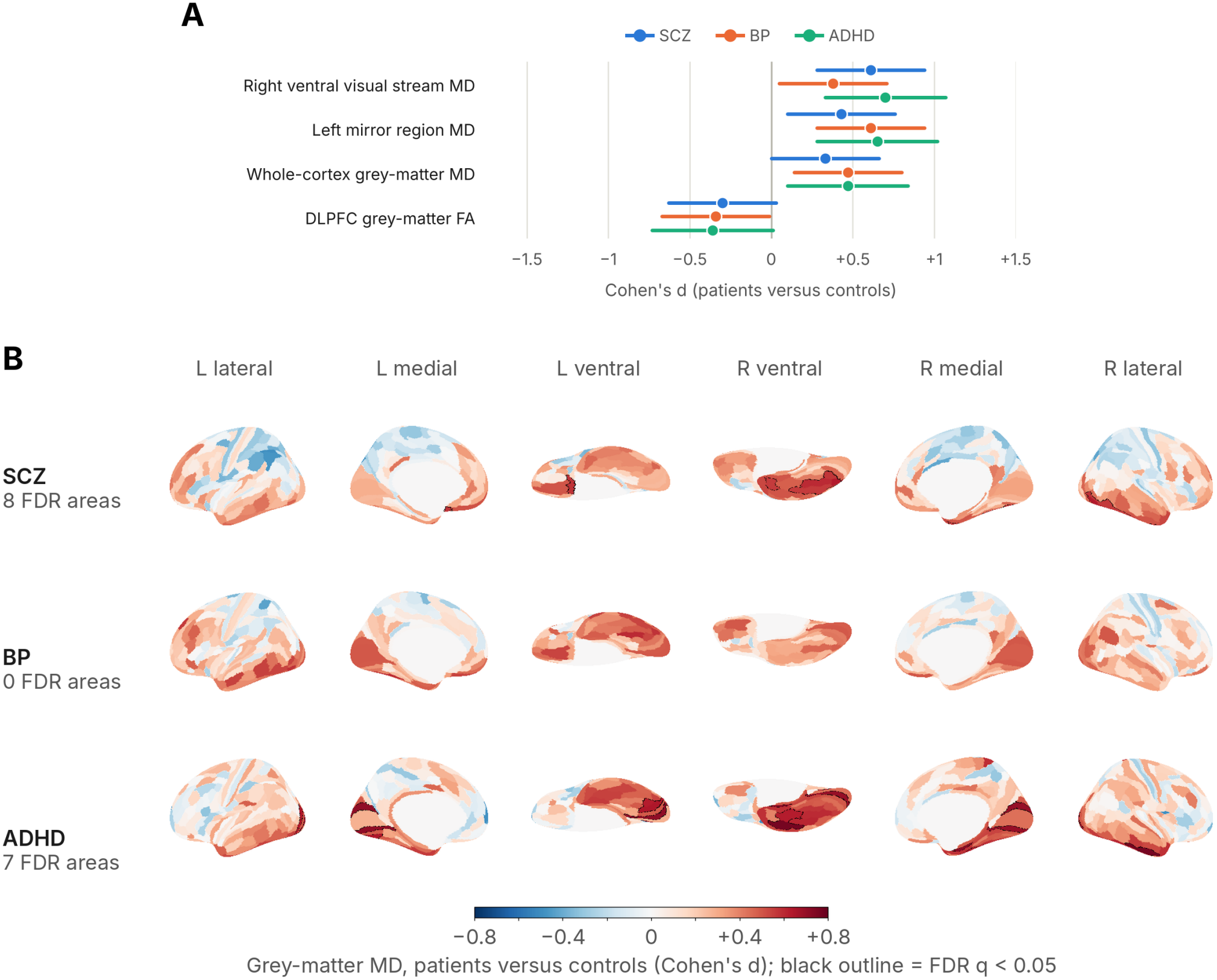
Grey-matter mean diffusivity is higher in all three patient groups, most strongly in right ventral visual cortex (Database 1). **A**, Grey-matter diffusion: mean diffusivity (MD) in a composite of nine right ventral visual stream areas, in the same areas of the left hemisphere (left mirror region) and across the whole cortex, and DLPFC grey-matter FA. The areas in **A** were selected from the schizophrenia contrast, so the bipolar and ADHD values are slightly inflated. Points are Cohen’s d (patients versus controls) and horizontal lines are 95% confidence intervals. Blue, schizophrenia (SCZ); orange, bipolar disorder (BP); green, ADHD; each group is compared with the same controls. **B**, Each map shows Cohen’s d for MD in each of the 360 Glasser cortical areas, patients versus controls, for schizophrenia (top row), bipolar disorder (middle) and ADHD (bottom), in lateral, medial and ventral views of the left and right hemispheres. Red means higher and blue lower MD in patients; black outlines mark areas that survived false discovery rate correction (q < 0.05), and the number of such areas is given for each group.

The third robust finding was a shift of the cingulo-opercular network toward the sensory end of the principal connectivity gradient in schizophrenia (d = −0.73 [−1.09, −0.37]), consistent on both scanners. Global connectivity, graph measures, intrinsic timescales and white-matter microstructure did not differ reliably in any group (Table S11).

Relative to the control distribution, 72% [58, 83] of patients with schizophrenia had at least one region with an extreme deviation in cortical thickness, versus 45% [36, 54] of controls. No single region was affected in more than 18% [10, 31] of patients.

### Patients with schizophrenia showed severe cognitive impairment but normal working-memory activation

Patients with schizophrenia showed a broad and severe cognitive deficit (composite d = −1.61 [−1.94, −1.28]; Fig. 5A). Of these patients, 54% [40, 67] scored below the controls’ 5th percentile. The deficit was largest for verbal learning (d = −1.38) and vocabulary (d = −1.29). The deficits in bipolar disorder (d = −0.50) and ADHD (d = −0.45) were milder. In the scanner, patients with schizophrenia were less accurate on the working-memory task (d = −0.78 [−1.14, −0.41]; Fig. 5B) and slower to respond. The task model passed two checks: visual cortex responded to the dot array (t = 15.4), and controls engaged a frontoparietal network during maintenance. Despite their poorer performance, the task activation of patients with schizophrenia did not differ from that of controls (Fig. 5B). The DLPFC maintenance × load response was d = −0.10 [−0.47, +0.27], the frontoparietal network × load response d = −0.09 [−0.45, +0.28], and PM→DLPFC coupling d = +0.06 [−0.30, +0.43]. Adjusting for accuracy did not change these results. A larger mediodorsal-thalamus load response in schizophrenia (d = +0.57 [+0.21, +0.94]) appeared on one scanner only. Unexpectedly, PM→DLPFC coupling rose more with load in ADHD (d = +0.52 [+0.15, +0.89]). Both results were exploratory.

**Fig. 5.**
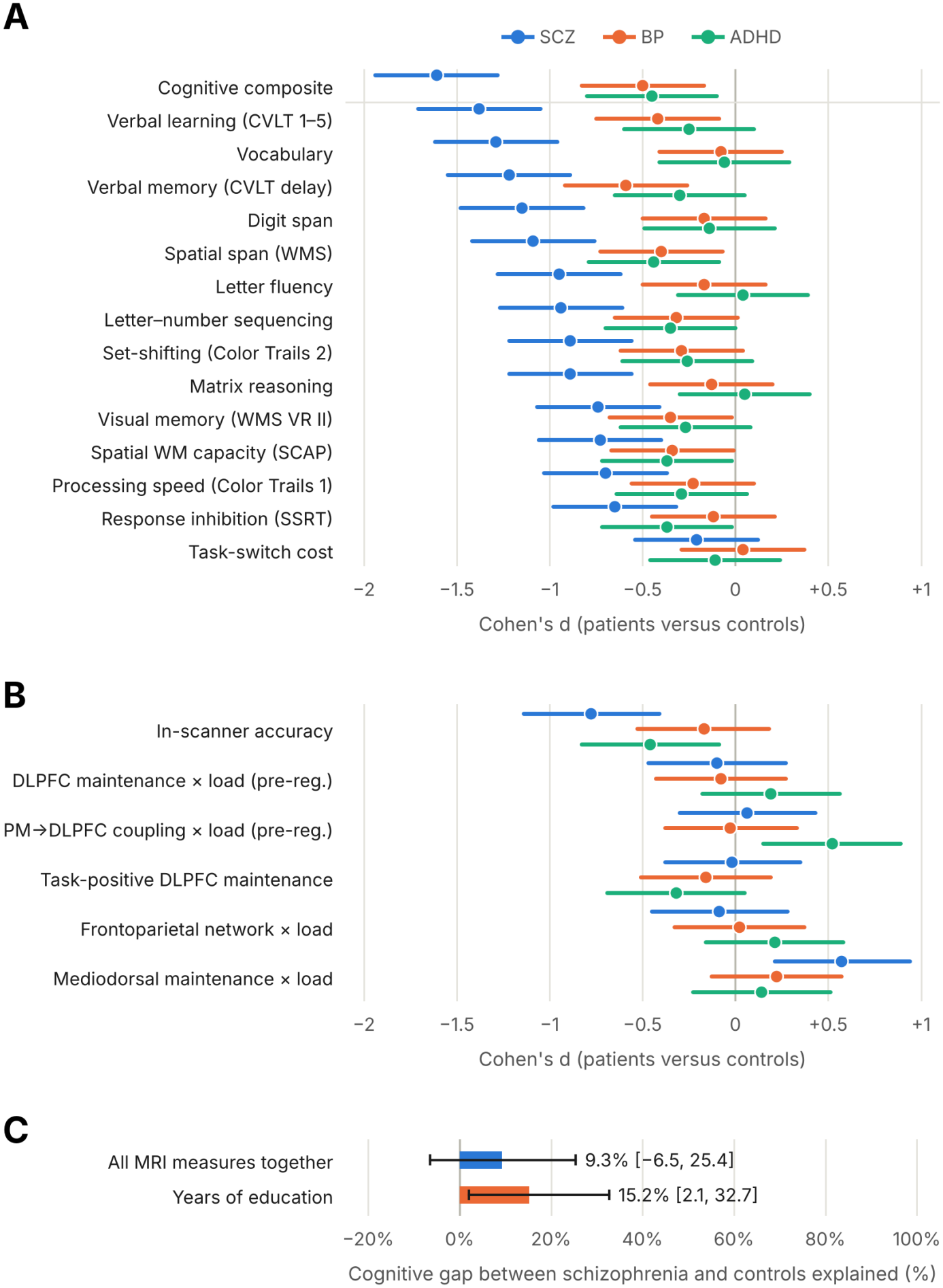
Cognition, working-memory activation and the share of the cognitive deficit accounted for by MRI (Database 1). Points are Cohen’s d (patients versus controls) and horizontal lines are 95% confidence intervals. In **A**, effects are adjusted for age and sex; in **B**, for age, sex, scanner and mean framewise displacement; negative values mean worse performance or a smaller brain response in patients. Blue, schizophrenia; orange, bipolar disorder; green, ADHD. **A**, The 14 cognitive tests and their composite. **B**, The spatial working-memory capacity (SCAP) task during fMRI: in-scanner accuracy, the DLPFC response to increasing memory load (pre-registered), load-dependent PM→DLPFC coupling (pre-registered), maintenance activity in task-positive DLPFC areas, the frontoparietal network response to load, and the mediodorsal thalamus maintenance response to load. Sample sizes for the task are given in Table 2. **C**, The cognitive gap is the difference in the cognitive composite between patients with schizophrenia and controls. Each bar shows how much of that gap disappeared when a set of covariates was added to the group comparison: all structural, diffusion and resting-state MRI measures together (blue), or years of education alone (orange). Error bars are 95% bootstrap confidence intervals (2,000 resamples). The MRI measures reduced the gap by 9.3% [−6.5, 25.4], an interval that includes zero, and education by 15.2% [2.1, 32.7].

The pre-registered DLPFC region proved functionally mixed. Areas 46, 9-46d and p9-46v activated during maintenance, whereas 8Ad and 8Av deactivated (t = −9 and −6). A task-positive lateral prefrontal set (p9-46v, 46, 9-46d, 8C and IFJp) was therefore added as an exploratory outcome. It did not differ in schizophrenia either (d = −0.02 [−0.38, +0.35]). Finally, all structural, diffusion and resting-state measures together reduced the cognitive gap between patients with schizophrenia and controls by 9% [−7, 25]. Years of education alone reduced it by 15% [2, 33] (Fig. 5C). The bootstrap interval for the MRI contribution includes zero, so the imaging measures may explain none of the deficit. Neither the DLPFC load response nor PM–DLPFC coupling predicted task accuracy (|ρ| ≤ 0.11). Table 6 summarises the main MRI results, pre-registered and exploratory, for the three patient groups.

**Table 6.** Summary of the main MRI results. Values are Cohen’s d [95% CI] for each patient group compared with controls, and the last column states what each result shows. A dash marks a value that is not reported for that group. SCZ, schizophrenia; BP, bipolar disorder; ADHD, attention-deficit hyperactivity disorder; DLPFC, dorsolateral prefrontal cortex; FA, fractional anisotropy; MD, mean diffusivity; PM, medial pulvinar; H1 and H2, pre-registered hypotheses.

| Measure | SCZ | BP | ADHD | What the result shows |
|---|---|---|---|---|
| DLPFC grey-matter FA (H1) | −0.30 [−0.63, +0.03] | −0.34 [−0.67, −0.01] | −0.36 [−0.73, +0.01] | The pre-registered prediction was not supported: FA was not higher in schizophrenia, and all three patient groups tended to be lower. |
| PM–DLPFC connectivity at rest (H2) | −0.18 [−0.54, +0.18] | — | — | The pre-registered prediction was not supported: connectivity was not weaker in schizophrenia. |
| PM→DLPFC coupling with working-memory load | +0.06 [−0.30, +0.43] | −0.03 [−0.38, +0.33] | +0.52 [+0.15, +0.89] | The pre-registered prediction was not supported in schizophrenia; coupling rose more with load in ADHD, an exploratory finding. |
| Mean cortical thickness, scanner 35426 / 35343 | −0.97 [−1.54, −0.40] / +0.11 [−0.33, +0.55] | −0.93 (scanner 35426) | — | The cortex was thinner in schizophrenia and bipolar disorder on scanner 35426 only, so this effect depends on the scanner. |
| Auditory-network connectivity | −0.66 [−1.02, −0.30] (within auditory cortex) | −0.76 [−1.11, −0.41] (auditory–language) | near 0 | Connectivity was lower in both psychotic disorders, on both scanners, but not in ADHD. |
| Right ventral visual grey-matter MD | +0.61 [+0.28, +0.94] | +0.38 [+0.05, +0.71] | +0.70 [+0.33, +1.07] | Diffusivity was higher in all three patient groups, so the change is robust but not specific to schizophrenia. |
| Cingulo-opercular gradient position | −0.73 [−1.09, −0.37] | −0.32 | −0.21 | The shift was robust in schizophrenia and smaller in bipolar disorder and ADHD. |
| Cognitive composite | −1.61 [−1.94, −1.28] | −0.50 [−0.83, −0.17] | −0.45 [−0.80, −0.10] | Cognition was severely impaired in schizophrenia and mildly impaired in bipolar disorder and ADHD. |
| In-scanner working-memory accuracy | −0.78 [−1.14, −0.41] | −0.17 [−0.53, +0.18] | −0.46 [−0.83, −0.09] | Accuracy was lower in schizophrenia and ADHD, but not in bipolar disorder. |

## Discussion

The predicted PM–prefrontal signature was observed neither with MRI nor with EEG in chronic schizophrenia, nor with EEG at the first episode. The reproducible alterations lay instead in sensory systems, and MRI measures accounted for little of the marked cognitive deficit.

### Developmental timing, imaging resolution and cross-species differences may explain the absence of the predicted changes

Several factors may explain the observed results of this study. The PM–prefrontal mechanism may act during a developmental window. In a non-human primate study, neonatal lesions of the PM resulted in an immature prefrontal phenotype in adulthood [26], and the left PM was smaller at follow-up in adolescents with subthreshold psychotic experiences [84]. The patients studied here, by contrast, were chronically ill (see Database 1 in Methods), 90% received antipsychotic medication, which alters functional connectivity within weeks [85], and their prefrontal diffusion profile suggested reduced tissue density rather than immaturity. The EEG results fit this explanation less well, because the predicted changes were also absent at the first episode, before prolonged illness and treatment. Marked inter-individual heterogeneity [86–89], with no regional deviation in more than 18% of patients, may also have diluted effects confined to a subgroup.

Methodological limits may also have contributed. At 1-mm resolution the PM comprises only 30–40 voxels, and the smaller pulvinar, including the PM, reported post mortem [23–25] has not been matched by in-vivo studies of thalamic nuclei, which find the most consistent reductions in the mediodorsal nucleus rather than the pulvinar [90–92]; measures sensitive to tissue microstructure may be more informative [93]. Thalamocortical alterations may also not involve the PM. The present data reproduced the sensorimotor hyperconnectivity of the established pattern [27,28,30,32,94], as previously reported in this dataset [34,51], but not the prefrontal hypoconnectivity attributed mainly to the mediodorsal nucleus [94] (mediodorsal–DLPFC d = −0.08). Thalamic dysconnectivity also varies with illness stage, method and task [95–97], and reduced pulvinar and PM activation has been reported during stimulus-driven tasks not examined here [98–100]. In addition, anatomically corresponding prefrontal areas in non-human primates and humans may not be functionally equivalent. The pre-registered DLPFC region [26,62] spans three functional networks [68], and its areas responded in opposite directions during the working-memory task, so that averaged effects may cancel.

### Cognitive deficits may reflect task-related rather than resting oscillatory dysfunction

Gamma reductions in schizophrenia are well established for driven responses, such as the 40 Hz auditory steady-state response and task-induced gamma [10,11,101], whereas resting gamma power is, if anything, modestly increased [102]. The most comparable study likewise found no difference in resting gamma or the aperiodic exponent, but reduced coupling between gamma activity and the BOLD signal in auditory cortex [103,104], and the aperiodic spectrum in schizophrenia is generally unchanged or steeper rather than flatter [42,45–47,105]. Tone-evoked gamma was not significantly lower [106], and the 40 Hz response could not be tested [11,35,36]. Gamma oscillations, which depend on PV interneurons [16,17], support working memory. Prefrontal gamma increases with memory load in healthy individuals [107], and its control-related increase is reduced in schizophrenia [108], already at the first episode and independently of medication [109]. A marked working-memory deficit with normal resting gamma therefore suggests that the oscillatory contribution to the deficit lies in task-related recruitment of gamma synchrony, which resting recordings do not capture [15,18], although MRI and EEG came from different individuals.

The higher theta power in chronic patients (d ≈ +0.7) reproduces a well-replicated resting finding [9,40,46] and cannot be attributed to aperiodic flattening [110]. It may reflect a thalamocortical dysrhythmia [111] or antipsychotic treatment, which increases slow-wave power [112], in keeping with its absence at the first episode, a comparison confounded by recording condition. Higher frontal and insular theta has been associated with poorer cognition [46]. Because resting EEG abnormalities are heterogeneous [113], the pre-specified features capture only part of the profile of the illness.

### Altered sensory networks may contribute to the cognitive deficit through a bottom-up route

Lower auditory-network connectivity in both psychotic disorders parallels the reduction in mismatch negativity shared by schizophrenia and bipolar disorder [114], a response that depends on gamma activity mediated by PV interneurons [39]. The reduced N1 suppression to self-generated tones in the Button-Tone sample [54] points to a disturbed corollary discharge from motor to auditory cortex, and auditory–language connectivity has been linked to hallucinations in the larger Bipolar and Schizophrenia Network on Intermediate Phenotypes (B-SNIP) cohort [115,116]. Higher diffusivity in right ventral occipito-temporal cortex without cortical thinning agrees with previous reports [117,118] and has been associated with social cognition at illness onset [117]. Its presence in bipolar disorder and ADHD suggests a correlate of illness shared across diagnoses [119–122], notable because ADHD does not usually share the structural factor common to psychotic and mood disorders [123–125], possibly reflecting increased extracellular water [126]. The shift of the cingulo-opercular network towards the sensory end of the principal gradient resembles the compressed cortical hierarchy reported in schizophrenia [127]. Because this salience network links sensory input to executive control and its interactions with visual cortex and the DLPFC are weakened in schizophrenia [128], sensory deficits can propagate to higher cognition [129], suggesting a bottom-up route to the cognitive deficit rather than a primary failure of PM–prefrontal input.

### Cortical, network and neurodevelopmental mechanisms may underlie the cognitive deficit

Patients scored 1.6 standard deviations below controls, replicating the working-memory deficit reported in this dataset [50], yet all MRI measures together reduced this difference by only 9% (95% confidence interval −7 to 25%), less than years of education (15%). This accords with the small brain–behaviour associations observed even in very large samples [130,131]. Because DLPFC activation, its load modulation and PM–DLPFC coupling did not differ, despite lower accuracy and the strong dependence of prefrontal activation on performance [7,8,132], the deficit is unlikely to result from a failure of the PM–prefrontal pathway. It may arise within cortical circuits, through PV-interneuron dysfunction that impairs task-related gamma synchrony [15,18], or from distributed network dysfunction shared across diagnoses [116,120], in keeping with the milder deficits in bipolar disorder and ADHD; other higher-order thalamic nuclei may contribute [21], although the mediodorsal load effect was exploratory. A neurodevelopmental origin is also likely. Children who later develop schizophrenia show early verbal deficits followed by a growing lag in working memory and processing speed [133], cognitive decline precedes the onset of psychosis by almost a decade [134], and the large vocabulary deficit in the present sample (d = −1.29) is in keeping with such an early origin. Longitudinal studies from adolescence onwards are needed to distinguish these trajectories.

### Strengths and limitations

The main strengths of this study are its design and analysis. The primary hypotheses were pre-registered with pre-specified robustness criteria, which limit analytical flexibility, low power and heterogeneity hidden by group means [86–88,135–137]; the predictions were tested in independent MRI and EEG databases; and the analyses were scripted and independently validated. This study has some limitations. The patient samples were modest and consisted of chronically ill and mostly medicated patients, controls were unevenly distributed across scanners, and the design was cross-sectional, with MRI and EEG obtained from different individuals. In addition, Database 1 was acquired at two sites with two scanner software versions [48], and the established structural effects of schizophrenia depended on the scanner. On scanner 35426 they matched or exceeded the ENIGMA estimates (cortical thickness d = −0.97 versus −0.52 [3]; white-matter FA d = −0.81 versus −0.42 [5]), whereas pooled across scanners they were about one-third as large, and the corpus callosum [5,138] did not differ on either scanner. Site effects of this size are well documented [139–141], so pooled analyses of ds000030 that model scanner only as a main effect are likely to underestimate the effects of schizophrenia, in keeping with the small brain-age gap reported in this cohort [142] compared with other cohorts [143] (Table S12). The resting-state scans were short, diffusion imaging was of standard resolution, and resting sensor-level EEG was recorded under different conditions across datasets. The exploratory findings require replication.

### Conclusions

In conclusion, the predicted PM–prefrontal signature was not observed in chronic or first-episode schizophrenia despite marked working-memory impairment, and the reproducible alterations lay in sensory networks. A definitive test will require early-course cohorts with MRI and EEG in the same individuals, such as the Accelerating Medicines Partnership Schizophrenia programme (AMP SCZ) [104], higher-resolution thalamic imaging [144] and evoked markers such as the 40 Hz auditory steady-state response, with replication in multi-site datasets such as B-SNIP.

## Data availability

All data analysed in this study were recorded by other investigators and are openly available; Table 1 gives the source, licence and access date of each dataset. Database 1 is the UCLA Consortium for Neuropsychiatric Phenomics LA5c study, OpenNeuro ds000030 (CC0) [48]. Database 2 is available on Zenodo (doi:10.5281/zenodo.14808296, CC BY 4.0) [52], with its analysis code on GitHub (`samuelracz/schizophrenia_EI_variability`). The first-episode EEG datasets are OpenNeuro ds003944 and ds003947, version 1.0.1 (CC0) [53]. The Button-Tone EEG dataset is available on Kaggle (broach/button-tone-sz) [55], from the study of Ford et al. [54]; the dataset page states no licence. The ASZED-153 dataset is available on Zenodo (doi:10.5281/zenodo.14178398, CC BY) [56].

## Code availability

Pre-registrations with dated amendments, analysis scripts, processing logs, participant-level features and summary statistics are available from the authors.

## Acknowledgements

We thank the participants of all the studies analysed here. We thank the investigators who collected these data and shared them openly: the UCLA Consortium for Neuropsychiatric Phenomics, supported by the NIH Roadmap for Medical Research (grants UL1DE019580, UL1RR024911, RL1MH083268, RL1MH083269, RL1DA024853, RL1MH083270, RL1LM009833, PL1MH083271 and PL1NS062410); Frigyes Samuel Racz, Gabor Csukly and colleagues (Semmelweis University, Budapest), who shared raw EEG, clinical data and analysis code; Dean Salisbury, Dylan Seebold and Brian Coffman (University of Pittsburgh); Judith M. Ford, Vanessa A. Palzes, Brian J. Roach and Daniel H. Mathalon (San Francisco VA Medical Center and University of California, San Francisco); and S. K. Mosaku, E. O. Olateju, K. P. Ayodele and colleagues (Obafemi Awolowo University, Nigeria). We also thank OpenNeuro, Zenodo and Kaggle for hosting these datasets. Finally, we thank the developers of the open-source software used here: MNE-Python, FOOOF, NumPy, SciPy, statsmodels, scikit-learn, fMRIPrep, FreeSurfer, SynthSeg and the ENIGMA Toolbox.

## Competing interests

The authors declare no competing interests.

## Supplementary Information

### Supplementary tables

**Table S1.** First-episode psychosis EEG samples after quality control. Mean (SD) unless stated. FEP, first-episode psychosis.

|  | ds003944 FEP | ds003944 controls | ds003947 FEP | ds003947 controls |
|---|---|---|---|---|
| Recordings available | 50 | 32 | 31 | 30 |
| Recordings excluded (< 60 clean epochs) | 2 | 4 | 0 | 2 |
| Participants analysed | 45 | 27 | 31 | 28 |
| Age, years | 22.6 (4.9) | 22.0 (4.0) | 23.4 (4.7) | 24.4 (5.2) |
| Male, % | 71 | 67 | 71 | 57 |
| Clean 2-s epochs per recording | 134 | 134 | 134 | 130 |
| Main sampling rate | 1000 Hz | 1000 Hz | 3000 Hz | 3000 Hz |

**Table S2.** First-episode sensitivity analyses of the primary outcomes (ds003944). Cohen’s d [95% CI], FEP (first-episode psychosis) versus controls, adjusted for age and sex; n is FEP / controls. ICA, independent component analysis.

| Analysis | n | H1-EEG: frontal relative gamma | H2-EEG: frontal aperiodic exponent |
|---|---|---|---|
| Pre-registered model, after Amendment B | 45 / 27 | −0.05 [−0.54, +0.43] | +0.10 [−0.39, +0.59] |
| Before Amendment B (repeat recordings counted as separate participants) | 48 / 28 | −0.07 [−0.55, +0.40] | +0.12 [−0.35, +0.60] |
| At least 120 clean epochs | 39 / 23 | +0.12 [−0.40, +0.65] | −0.06 [−0.58, +0.47] |
| + clean epochs, bad channels and ICA components as covariates | 45 / 27 | −0.04 [−0.53, +0.44] | +0.10 [−0.39, +0.58] |
| + temporal muscle index | 45 / 27 | −0.04 [−0.53, +0.44] | — |
| Spectral fit R<sup>2</sup> ≥ 0.90 | 43 / 23 | — | −0.22 [−0.74, +0.30] |
| Single-recording participants only | 42 / 26 | −0.02 [−0.52, +0.48] | +0.07 [−0.43, +0.57] |
| Published sample (44 / 28 identifiers), original recordings only | 42 / 24 | −0.14 [−0.65, +0.37] | +0.22 [−0.29, +0.73] |

**Table S3.**
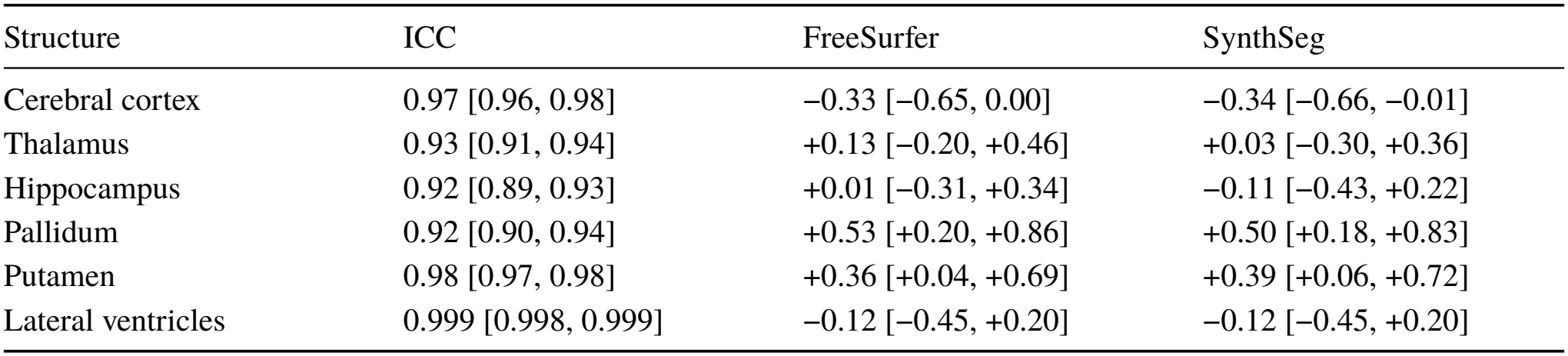
FreeSurfer versus SynthSeg in all 265 participants. Agreement is the intraclass correlation coefficient, ICC(3,1) [95% bootstrap CI]; the last two columns give SCZ (schizophrenia) versus controls, d [95% CI], adjusted for intracranial volume from the same method.

| Structure | ICC | FreeSurfer | SynthSeg |
|---|---|---|---|
| Cerebral cortex | 0.97 [0.96, 0.98] | −0.33 [−0.65, 0.00] | −0.34 [−0.66, −0.01] |
| Thalamus | 0.93 [0.91, 0.94] | +0.13 [−0.20, +0.46] | +0.03 [−0.30, +0.36] |
| Hippocampus | 0.92 [0.89, 0.93] | +0.01 [−0.31, +0.34] | −0.11 [−0.43, +0.22] |
| Pallidum | 0.92 [0.90, 0.94] | +0.53 [+0.20, +0.86] | +0.50 [+0.18, +0.83] |
| Putamen | 0.98 [0.97, 0.98] | +0.36 [+0.04, +0.69] | +0.39 [+0.06, +0.72] |
| Lateral ventricles | 0.999 [0.998, 0.999] | −0.12 [−0.45, +0.20] | −0.12 [−0.45, +0.20] |

**Table S4.** Software used in this study. Versions are given where they were recorded at run time. Custom code means scripts written for this study; all scripts, with checksums and processing logs, are archived with the pre-registrations (see Code availability).

| Step | Software | Reference |
|---|---|---|
| *MRI (Database 1)* |  |  |
| Cortical reconstruction, subcortical volumes, Euler number | FreeSurfer 8.2.0 (recon-all) | [60] |
| Thalamic nuclei | FreeSurfer 8.2.0 (segment_subregions thalamus) | [61] |
| Cortical parcellation | HCP-MMP1 annotation on fsaverage, mapped with FreeSurfer 8.2.0; volume labels with mri_aparc2aseg | [62] |
| Independent segmentation check | SynthSeg, robust mode (mri_synthseg, FreeSurfer 8.2.0) | [63] |
| Diffusion correction and tensor fit | FSL eddy (eddy_cpu) and dtifit, FSL | [64,65] |
| Diffusion registration and cortical sampling | FreeSurfer 8.2.0 (bbregister, mri_vol2surf, mri_segstats) | [66] |
| fMRI preprocessing | fMRIPrep 24.1.1 (Docker image nipreps/fmriprep:24.1.1; FreeSurfer reconstruction not rerun) | [67] |
| Denoising, region time series, connectivity | Custom Python (NumPy, SciPy, NiBabel, pandas), run in the fMRIPrep container | [145–147] |
| Network measures, gradients, intrinsic timescales | Custom Python (NumPy, SciPy; gradients by diffusion-map embedding with Procrustes alignment) | [145,146] |
| Network-based statistic | Custom Python with NetworkX (\|t\| > 3.0; 1,000 permutations) | [79,80] |
| Spectral DCM, PEB and Bayesian model reduction | SPM, development version (GitHub, October 2026), under GNU Octave 8.4 | [69,70] |
| SCAP task model and gPPI | Custom Python (NumPy, SciPy, statsmodels) | [71] |
| Comparison with ENIGMA | ENIGMA Toolbox summary statistics (GitHub repository, accessed October 2026) | [81] |
| *EEG* |  |  |
| Reading, filtering, interpolation, re-referencing, ICA, epochs, spectra | MNE-Python 1.12.1; Curry files read through MNE with the curryreader package | [72,148] |
| Independent component analysis | FastICA (scikit-learn, called by MNE) | [73,149] |
| Aperiodic exponent, alpha peak | FOOOF 1.1 | [43] |
| Button-Tone wavelets and phase consistency | Custom Python (NumPy, SciPy) | [74] |
| *Statistics and figures (both modalities)* |  |  |
| Regression with HC3 errors, FDR, power | statsmodels (0.15.0 for EEG) | [75,78,150] |
| Rank tests, correlations, distributions | SciPy (1.18.1 for EEG) | [146] |
| Freedman–Lane permutation, bootstrap, ICC, mediation, normative deviations, random-effects meta-analysis | Custom Python (NumPy, statsmodels) | [77,82] |
| Figures | Matplotlib; cortical surface maps with nilearn | [151,152] |

**Table S5.**
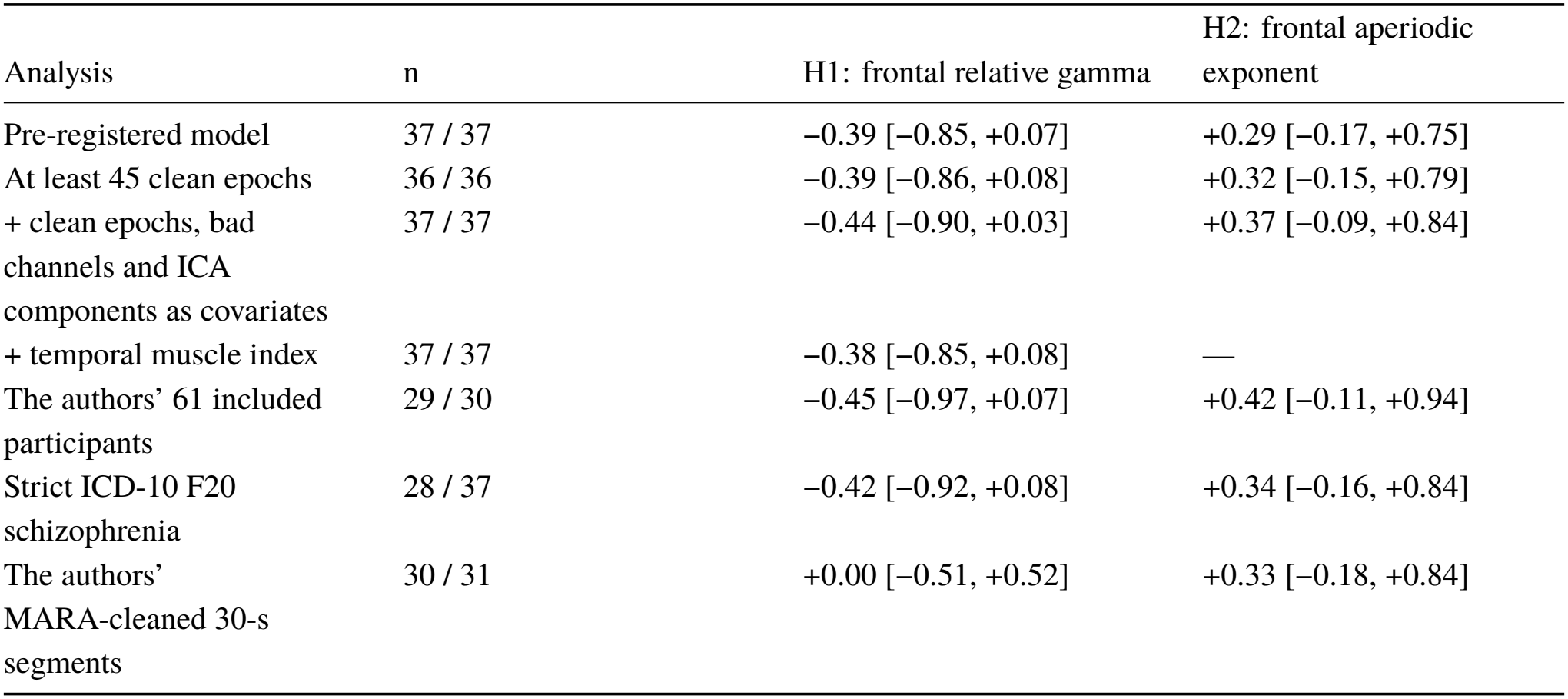
Database 2 sensitivity analyses of the primary EEG outcomes. Cohen’s d [95% CI], patients versus controls, adjusted for age and sex; n is patients / controls. ICA, independent component analysis; F20, ICD-10 schizophrenia.

**Table S6.**
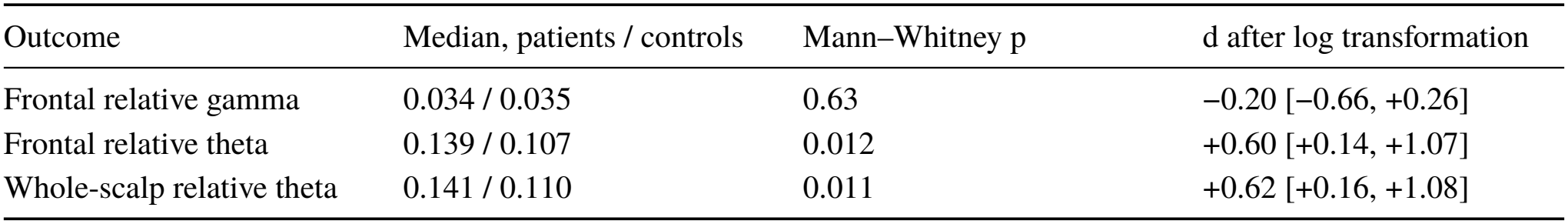
Database 2 distribution checks (exploratory): group medians and rank-based tests for the outcomes with the largest effects.

| Outcome | Median, patients / controls | Mann–Whitney p | d after log transformation |
|---|---|---|---|
| Frontal relative gamma | 0.034 / 0.035 | 0.63 | −0.20 [−0.66, +0.26] |
| Frontal relative theta | 0.139 / 0.107 | 0.012 | +0.60 [+0.14, +1.07] |
| Whole-scalp relative theta | 0.141 / 0.110 | 0.011 | +0.62 [+0.16, +1.08] |

**Table S7.**
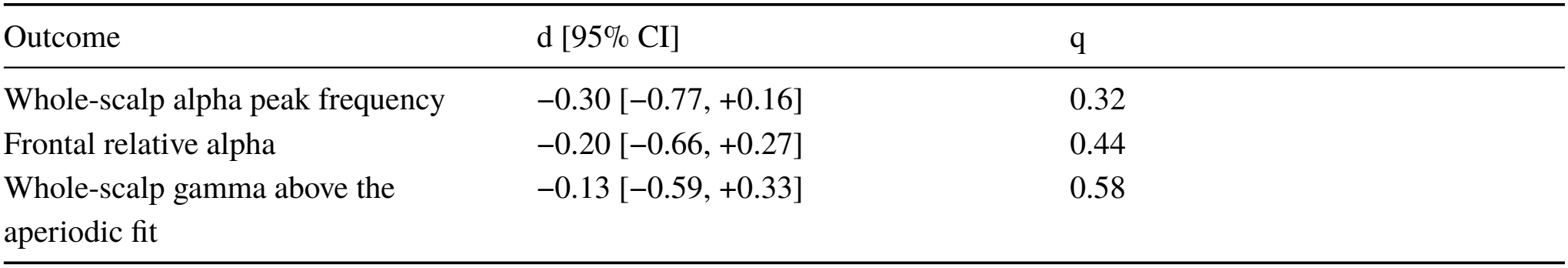
Database 2 remaining secondary EEG outcomes. Cohen’s d [95% CI], adjusted for age and sex; q values FDR-corrected across the ten secondary outcomes.

| Outcome | d [95% CI] | q |
|---|---|---|
| Whole-scalp alpha peak frequency | −0.30 [−0.77, +0.16] | 0.32 |
| Frontal relative alpha | −0.20 [−0.66, +0.27] | 0.44 |
| Whole-scalp gamma above the aperiodic fit | −0.13 [−0.59, +0.33] | 0.58 |

**Table S8.** First-episode psychosis EEG results. Cohen’s d [95% CI], FEP (first-episode psychosis) versus controls, adjusted for age and sex; primary-sample p values for H1-EEG and H2-EEG are uncorrected, q values FDR-corrected; sample sizes are FEP / controls.

| Outcome | ds003944, primary (45 / 27) | ds003947, replication (31 / 28) | Pooled, exploratory (76 / 55) |
|---|---|---|---|
| H1-EEG: frontal relative gamma | −0.05 [−0.54, +0.43], p = 0.83 | −0.13 [−0.65, +0.40] | −0.10 [−0.46, +0.25] |
| H2-EEG: frontal aperiodic exponent | +0.10 [−0.39, +0.59], p = 0.68 | +0.31 [−0.21, +0.84] | +0.23 [−0.12, +0.58] |
| Whole-scalp relative gamma | +0.15 [−0.34, +0.63], q = 0.77 | +0.17 [−0.35, +0.69] | +0.17 [−0.19, +0.52] |
| Whole-scalp aperiodic exponent | −0.06 [−0.54, +0.43], q = 0.88 | +0.11 [−0.41, +0.64] | +0.05 [−0.30, +0.40] |
| Frontal gamma above the aperiodic fit | +0.18 [−0.30, +0.67], q = 0.77 | −0.13 [−0.65, +0.39] | +0.04 [−0.31, +0.39] |
| Frontal relative theta | +0.17 [−0.31, +0.66], q = 0.77 | +0.17 [−0.36, +0.69] | +0.17 [−0.18, +0.52] |
| Whole-scalp relative alpha | −0.38 [−0.86, +0.11], q = 0.56 | −0.17 [−0.69, +0.35] | −0.31 [−0.66, +0.04] |
| Whole-scalp alpha peak frequency | +0.24 [−0.25, +0.73], q = 0.77 | −0.23 [−0.76, +0.30] | +0.05 [−0.31, +0.40] |

**Table S9.** First-episode remaining secondary EEG outcomes. Cohen’s d [95% CI], adjusted for age and sex; q values FDR-corrected across the ten secondary outcomes in ds003944.

| Outcome | ds003944 (45 / 27) | ds003947 (31 / 28) | Pooled, exploratory (76 / 55) |
|---|---|---|---|
| Frontal alpha peak frequency | −0.04 [−0.54, +0.47], q = 0.88 | +0.01 [−0.53, +0.55] | −0.03 [−0.39, +0.34] |
| Frontal relative alpha | −0.34 [−0.82, +0.15], q = 0.56 | −0.11 [−0.63, +0.42] | −0.26 [−0.61, +0.10] |
| Whole-scalp relative theta | +0.06 [−0.42, +0.55], q = 0.88 | +0.05 [−0.47, +0.57] | +0.05 [−0.30, +0.41] |
| Whole-scalp gamma above the aperiodic fit | +0.39 [−0.09, +0.88], q = 0.56 | +0.02 [−0.50, +0.54] | +0.22 [−0.14, +0.57] |
| Whole-scalp gamma above the aperiodic fit, + muscle index | +0.47 [−0.02, +0.96] | — | — |

**Table S10.** Button-Tone EEG results. Cohen’s d [95% CI], patients versus controls, adjusted for age and sex. SCZ, schizophrenia; HC, healthy controls; PPC, pairwise phase consistency.

| Outcome | n (SCZ/HC) | d [95% CI] | p |
|---|---|---|---|
| Evoked gamma, tone only (primary) | 49/32 | −0.41 [−0.86, +0.05] | 0.077 |
| Absolute evoked gamma power | 49/32 | −0.27 [−0.72, +0.18] | 0.24 |
| Evoked gamma, Cz only | 49/32 | −0.53 [−0.98, −0.08] | 0.023 |
| Evoked gamma + accepted-trial count | 49/32 | −0.41 [−0.86, +0.05] | 0.079 |
| Single-trial phase-locking (PPC) | 15/25 | −0.09 [−0.75, +0.57] | 0.78 |
| N1 suppression (integrity check) | 49/32 | −0.61 [−1.06, −0.16] | 0.009 |
| N1 amplitude, tone only (exploratory) | 49/32 | +0.58 [+0.13, +1.03] | 0.013 (q = 0.065) |
| Evoked gamma adjusted for N1 (post hoc) | 49/32 | −0.29 [−0.75, +0.16] | 0.20 |

**Table S11.** Exploratory findings and robustness checks. Cohen’s d [95% CI]. SCZ, schizophrenia; BP, bipolar disorder; ADHD, attention-deficit hyperactivity disorder; MD, mean diffusivity; FA, fractional anisotropy; PM, medial pulvinar; DLPFC, dorsolateral prefrontal cortex; SCAP, spatial working-memory capacity task; NBS, network-based statistic; FWE, family-wise error; VL, ventral lateral thalamus; CM, centromedian thalamus; ACC, anterior cingulate cortex.

| Finding | Group | All participants | Scanner 35343 / 35426 | Robust? | Specific? |
|---|---|---|---|---|---|
| R ventral visual grey-matter MD | SCZ | +0.61 [+0.28, +0.94] | +0.59 [+0.15, +1.03] / +0.66 [+0.09, +1.23] | Yes | No (BP +0.38, ADHD +0.70) |
| Cingulo-opercular gradient | SCZ | −0.73 [−1.09, −0.37] | −0.63 [−1.14, −0.12] / −1.08 [−1.68, −0.48] | Yes | Not tested |
| Auditory–language connectivity | BP | −0.76 [−1.11, −0.41] | −0.94 [−1.41, −0.47] / −0.32 [−0.92, +0.28] | Yes | Psychosis spectrum |
| Within-auditory connectivity | SCZ | −0.66 [−1.02, −0.30] | −0.74 [−1.25, −0.23] / −0.54 [−1.14, +0.06] | Yes | Psychosis spectrum |
| Auditory composite | SCZ+BP | −0.60 [−0.88, −0.32] | −0.69 [−1.06, −0.32] / −0.43 [−0.95, +0.09] | Yes | Absent in ADHD |
| VL–M1 / CM–caudate connectivity | SCZ | +0.40 [+0.04, +0.76] / +0.49 [+0.13, +0.85] | scanner-dependent | No | — |
| Whole-network hypoconnectivity (NBS) | BP | 641 edges, FWE p = 0.008 | not tested | — | — |
| Larger pregenual ACC area a24 | BP | +0.72 [+0.39, +1.05] | — | — | — |
| Global white-matter FA | SCZ / BP / ADHD | −0.28 / −0.06 / −0.17 | SCZ: −0.06 / −0.81 | No | — |
| Mediodorsal thalamus maintenance × load (SCAP) | SCZ | +0.57 [+0.21, +0.94] | +0.82 [+0.30, +1.34] / +0.03 [−0.57, +0.62] | No | — |
| PM→DLPFC coupling × load (SCAP) | ADHD | +0.52 [+0.15, +0.89] | — | Exploratory | — |
| Global connectivity, graph measures, intrinsic timescales | all | all CIs include 0 | — | — | — |

**Table S12.** Published analyses of the UCLA CNP dataset compared with the results of the present study.

| Study | Published finding | Present study |
|---|---|---|
| Poldrack et al., 2016 [48] | Data were acquired on two Trio scanners at two UCLA centres (B15 and B17). | A scanner × group interaction was observed, and the scanner headers confirmed the B15 and B17 acquisitions. |
| Haut et al., 2015 [50] | SCAP performance was lower than in controls in schizophrenia (g = −0.98), bipolar disorder (g = −0.27) and ADHD (g = −0.37). | SCAP capacity was lower than in controls in schizophrenia (d = −0.73), bipolar disorder (d = −0.34) and ADHD (d = −0.37). |
| Cao et al., 2018 [34] | Cerebello-thalamo-cortical hyperconnectivity was reported in schizophrenia. | Thalamo-motor hyperconnectivity was observed, but it depended on the scanner. |
| Kebets et al., 2019 [51] | Somatomotor networks were identified as transdiagnostic hubs. | The effects observed here were in the same direction. |
| Ballester et al., 2023 [142] | The brain-age gap in the UCLA schizophrenia cohort was +2.1 years and was not significant. | Pooled structural effects were small. |
| Volkmer et al., 2026 [153] | Deviations were individual, and at most 14% of patients shared a deviant region. | At most 18% of patients shared a deviant region. |

### Supplementary figures

**Fig. S1.**
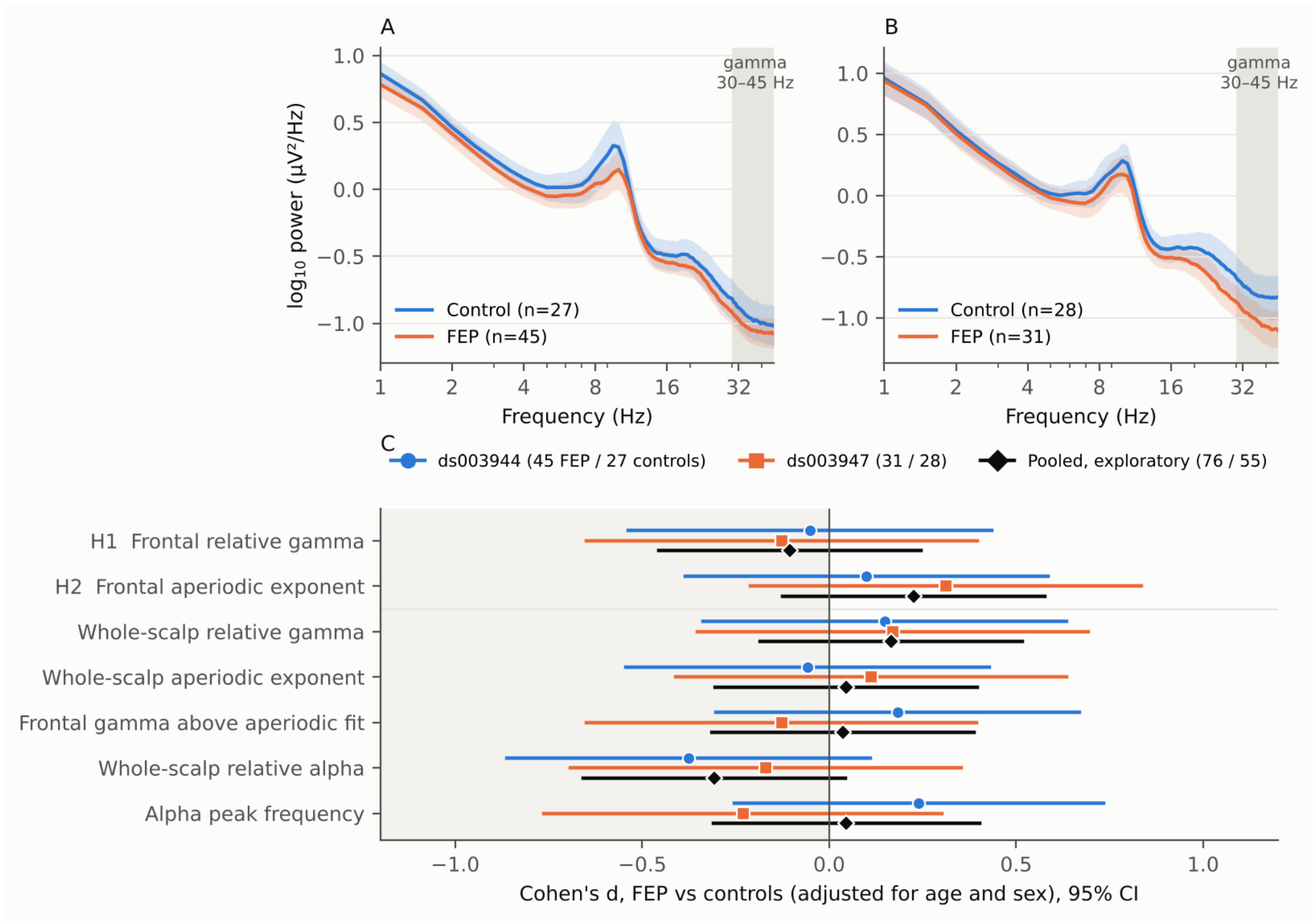
The predicted gamma and aperiodic changes were also absent at the first episode of psychosis. **A**,**B**, Average frontal power spectra during eyes-open rest in the primary (ds003944) and replication (ds003947) samples, for controls (blue) and patients with first-episode psychosis (FEP, orange), with group sizes in each legend. Shading is the 95% confidence interval of the group mean, and the grey band marks the gamma range (30–45 Hz). **C**, Group differences for the pre-registered (H1-EEG and H2-EEG, labelled H1 and H2) and secondary outcomes, patients versus controls, adjusted for age and sex. Points are Cohen’s d (patients versus controls) and horizontal lines are 95% confidence intervals. Blue circles, ds003944; orange squares, ds003947 (drawn in blue in Fig. 1C); black diamonds, pooled estimate across both samples (exploratory). The shaded area marks the direction predicted for H1 and H2 (lower values in patients).

**Fig. S2.**
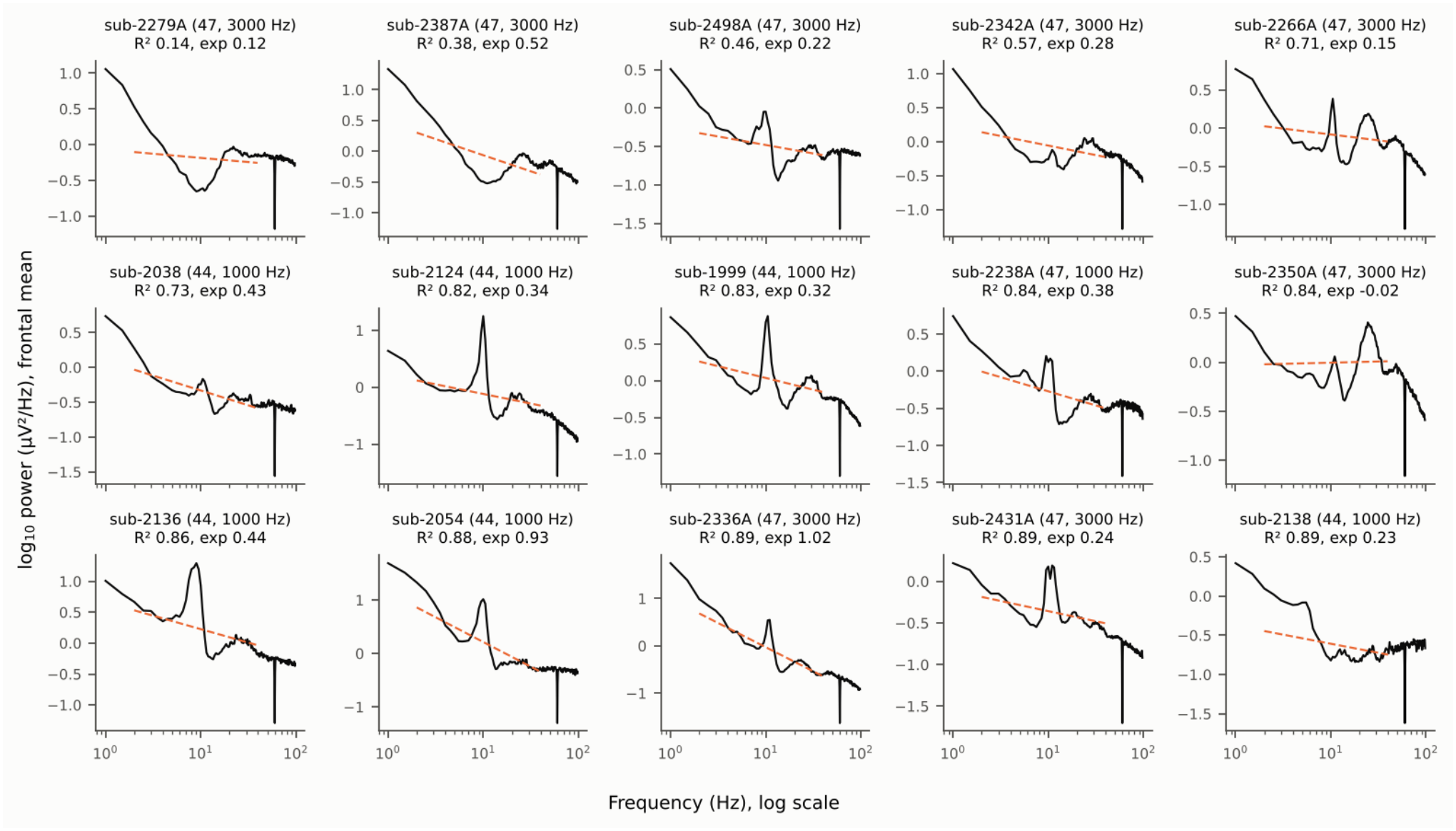
Frontal power spectra of the 15 first-episode recordings whose aperiodic fit was poor (R^2^ < 0.90). Each panel shows one recording, with power and frequency on logarithmic axes; the solid black line is the measured spectrum and the dashed red line the fitted aperiodic (1/f) component. Panel titles give the participant identifier, the dataset (44, ds003944; 47, ds003947), the sampling rate, the fit R^2^ and the estimated exponent. In these recordings the spectrum levels off above about 20 Hz, consistent with muscle or amplifier noise that a single 1/f model cannot capture. Poor fits were no more common in patients than in controls, and excluding the six poor fits in the primary sample left the exponent difference non-significant (d = −0.22 [−0.74, +0.30], versus +0.10 [−0.39, +0.59] with all recordings; Table S2), so the absence of a first-episode difference in the aperiodic exponent is not explained by poor fits.

**Fig. S3.**
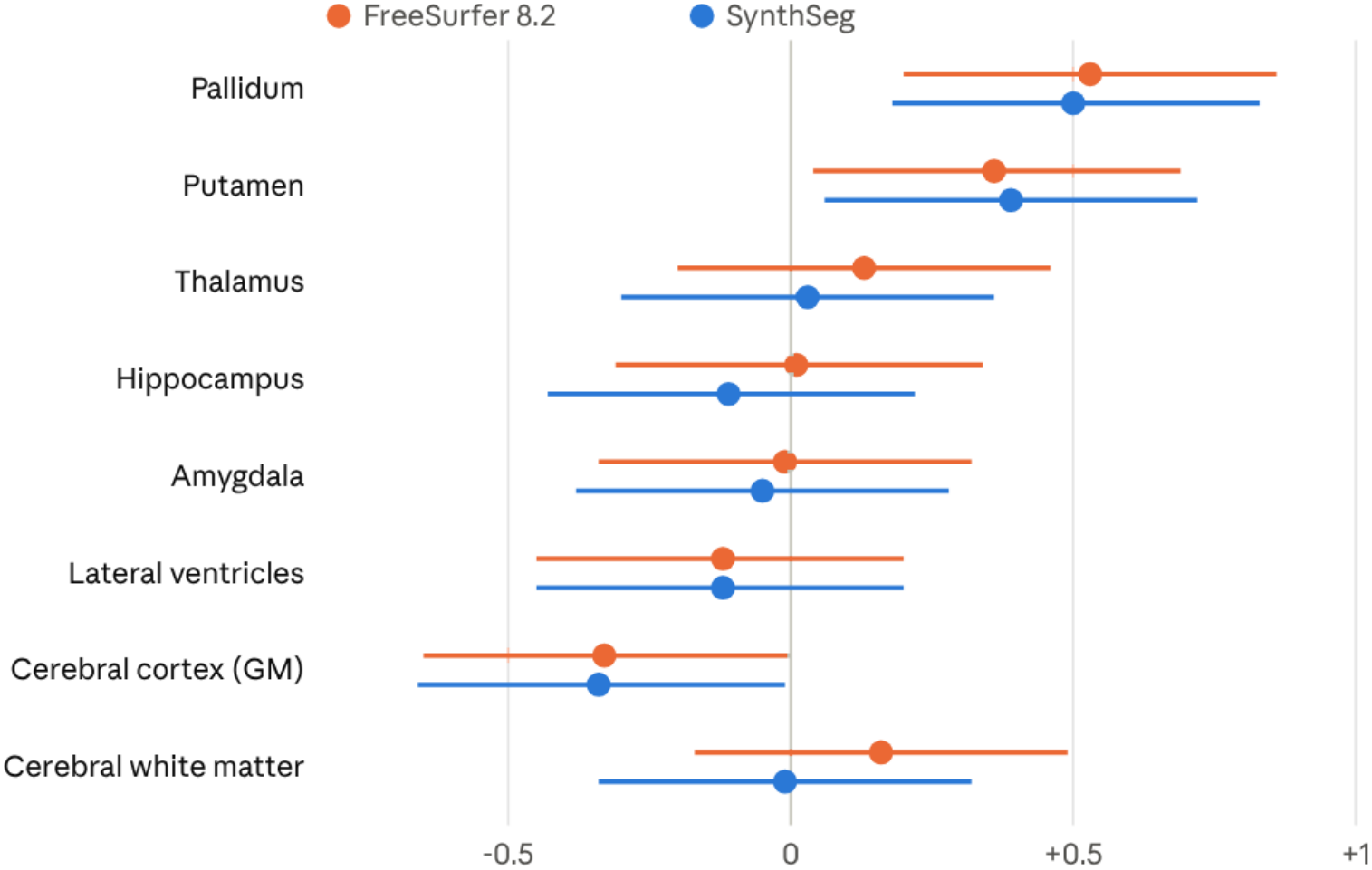
An independent segmentation method reproduces the FreeSurfer subcortical volume effects. Each row shows the volume difference between patients with schizophrenia and controls for one structure, measured with FreeSurfer 8.2 (orange) and with the deep-learning method SynthSeg (blue); each method’s own estimate of intracranial volume was used as a covariate. Points are Cohen’s d (patients versus controls) and horizontal lines are 95% confidence intervals. The two methods gave closely similar effects for most structures, including larger pallidum and putamen and no difference in thalamic or hippocampal volume. The horizontal axis is Cohen’s d; GM, grey matter.

## Notes

### Competing Interest Statement

The authors have declared no competing interest.

### Author Declarations

The study used ONLY openly available human data that were publicly available before the initiation of the study. No dataset required a data use agreement or application. The data were originally located at: 1. UCLA Consortium for Neuropsychiatric Phenomics LA5c study (MRI, cognition and symptoms), OpenNeuro ds000030, CC0: https://openneuro.org/datasets/ds000030 2. Resting-state EEG in chronic schizophrenia, Semmelweis University, Budapest, Zenodo, CC BY 4.0: https://doi.org/10.5281/zenodo.14808296 3. First-episode psychosis resting EEG, University of Pittsburgh, OpenNeuro ds003944 and ds003947 (version 1.0.1), CC0: https://doi.org/10.18112/openneuro.ds003944.v1.0.1 and https://doi.org/10.18112/openneuro.ds003947.v1.0.1 4. Button-Tone EEG dataset, San Francisco VA Medical Center and University of California, San Francisco, Kaggle: https://www.kaggle.com/datasets/broach/button-tone-sz 5. ASZED-153 African Schizophrenia EEG Dataset, Obafemi Awolowo University, Zenodo, CC BY: https://doi.org/10.5281/zenodo.14178398 All datasets are de-identified. Each original study obtained informed consent from participants and approval from its local ethics committee, as reported in the original publications.

